# The healthcare-travel carbon burden of multimorbidity in secondary care, investigations and community dispensing: a closed-cohort study of one million patient-years in NHS Greater Glasgow & Clyde

**DOI:** 10.64898/2026.11.26.26368943

**Authors:** S Padmanabhan, K Jeffrey, S Lip, ER Russell, JP Pell

**Affiliations:** School of Cardiovascular and Metabolic Health, University of Glasgow, Glasgow, UK; Centre for Data Science and AI, University of Glasgow, Glasgow, UK; Adam Smith Business School, University of Glasgow, Glasgow, UK; School of Health and Wellbeing, University of Glasgow, Glasgow, UK

**Author notes:** Correspondence: Professor Sandosh Padmanabhan Pontecorvo Chair of Pharmacogenomics Professor of Cardiovascular Genomics and Therapeutics BHF Glasgow Cardiovascular Research Centre University of Glasgow 126 University Place, Glasgow G12 8TA, UK.

**Keywords:** health-care carbon footprint, multimorbidity, patient travel, sustainable health care, NHS net zero

## Abstract

**Background:** Patient travel is a potentially modifiable part of health-care carbon. Multimorbidity concentrates health-care use, but its contribution is unquantified at population scale.

**Methods:** This retrospective closed cohort included 102,934 NHS Greater Glasgow & Clyde adult residents born 1956–1960, analysed over 2012–2021 (1,007,131 patient-years; 5,734 deaths). Multimorbidity was the count of recorded long-term conditions (77-label index; 0 to 5+). Modelled travel distances for linked hospital, emergency-department, laboratory-investigation and community-dispensing records were converted to carbon (0·16844 kg CO□e/km, average-car reference). Annual travel carbon was modelled with a Tweedie generalised linear model (headline marginal rate ratio) and two-part hurdle models (participation risk ratio; intensity ratio among patient-years with travel), adjusted for age, sex and year (cluster-robust standard errors).

**Findings:** In 2021, mean travel carbon was 2·76 kg CO□e per patient-year with no recorded conditions and 31·44 with five or more. The adjusted Tweedie rate ratio (≥5 vs 0) was 10·72 (95% CI 10·50–10·95), with a larger association for travel intensity (ratio 4·60 [4·51–4·70]) than for any travel (risk ratio 2·35 [2·33–2·37]). Community pharmacy accounted for 43·5% of modelled carbon under the dedicated-trip assumption; the rate ratio was 8·24 with pharmacy trips capped at 12 annually, 9·38 (9·09–9·69) for non-pharmacy carbon, and 6·65 (6·51–6·79) in an extreme scenario excluding patients without recorded contact (19·4%).

**Interpretation:** Recorded multimorbidity identifies patients with substantially higher modelled healthcare-travel carbon. Coordinating recurrent pharmacy, investigation and out-patient contacts, alongside lower-carbon transport, could reduce emissions without curtailing necessary care. Actual journeys, net savings, clinical quality, access and equity require evaluation.

**Funding:** British Heart Foundation; UK Research and Innovation; Pontecorvo endowment, University of Glasgow.

**Research in context:** *Evidence before this study:* Patient travel contributes to health-care greenhouse-gas emissions, but its relationship with multimorbidity remains poorly characterised. Previous studies have estimated emissions from individual health-care services and examined the potential of telemedicine to reduce travel; a person-level Greater Glasgow study modelled hospital-travel emissions around diagnosis for selected conditions, while a nationally representative US survey estimated emissions from reported health-care journeys, but none, to our knowledge, has related travel carbon to the full distribution of recorded multimorbidity, now the norm among older adults. We searched PubMed and Scopus from inception to Oct 8, 2026 using combinations of terms for health care, carbon emissions, patient travel and multimorbidity, alongside NHS net-zero policy reports. We found no population-scale longitudinal study examining how modelled healthcare-travel carbon varies across the number of recorded long-term conditions, or distinguishing its association with the likelihood of travel from the intensity of travel among those who travel.

*Added value of this study:* Using linked health records from 102,934 adults over a decade (1,007,131 patient-years), modelled healthcare-travel carbon rose steeply and monotonically with the number of recorded long-term conditions, with an approximately 11-fold difference in the adjusted travel-carbon rate between people with five or more conditions and those with none, and an approximately 6·5-fold difference in scenario sensitivity analyses that excluded or censored the person-time of patients with no recorded health-care contact. Separate models showed a larger relative association with travel intensity among those who travelled (ratio 4·60) than with the likelihood of any travel (risk ratio 2·35). Recurrent, routine contacts accounted for much of the modelled burden: community pharmacy contributed 43·5% under the assumption of one dedicated journey per dispensing day. Restricting pharmacy trips attenuated the association, but a graded relationship of similar size remained when pharmacy travel was excluded (adjusted rate ratio 9·38). The findings extend existing patient-travel carbon estimates by linking cumulative recorded morbidity to longitudinal patterns of health-care activity and identifying recurrent contacts as potential opportunities for coordinated, lower-carbon care.

*Implications of all the available evidence:* Recorded multimorbidity is strongly associated with modelled travel carbon for secondary care, investigations and community dispensing; travel to general practice was not captured. Because the burden is concentrated in routine, repeatable contacts, environmental sustainability should be integrated into the organisation of care for people with multiple long-term conditions. Coordinating appointments and investigations, redesigning medicines supply (for example, consolidated home delivery) and facilitating lower-carbon transport could reduce or replace patient journeys while preserving clinically necessary care. However, the achievable reductions cannot be established from modelled contacts alone, particularly because pharmacy journeys were inferred from dispensing records. Future evaluations should measure actual journeys, including transport mode, and net emissions, alongside clinical outcomes, accessibility and equity. Decarbonisation of health care should be pursued through better coordination and delivery of necessary care, rather than reducing access to it.

## Introduction

Health systems have committed to achieving net-zero carbon emissions, with NHS England and NHS Scotland among the first national health services to establish dated targets [1,2]. Meeting these commitments requires identifying sources of emissions that can be reduced without compromising access to care or clinical outcomes. Patient travel for consultations, investigations and medicines collection is a recognised but incompletely characterised component of the health-care carbon footprint [1–5]. Unlike emissions determined primarily by infrastructure or supply chains, patient-travel emissions are also shaped by how individual care is organised, including the frequency, location and coordination of contacts and the transport modes used.

Multimorbidity, defined as the coexistence of two or more long-term conditions, is increasingly prevalent with age and develops earlier in socioeconomically deprived populations [6]. Managing multiple conditions frequently requires repeated interactions with different parts of the health system, including prescribing and pharmacy dispensing, diagnostic investigations and out-patient review. Previous studies have quantified travel emissions for individual services and selected clinical conditions, including a longitudinal study of hospital travel in Greater Glasgow [3–5], while a nationally representative US survey estimated 35·7 million tonnes of CO□e annually from reported health-care journeys [7]. However, the relationship between accumulating multimorbidity and healthcare-travel emissions has not been characterised longitudinally at population scale. Nor is it known whether greater travel burden in people with multimorbidity reflects a higher likelihood of travelling for care, greater travel intensity among those who travel, or both. This distinction could inform the design of interventions to reduce or replace patient journeys.

Annual healthcare-travel carbon has a semicontinuous distribution, with many patient-years without a recorded travel-generating contact and a highly skewed distribution among those with travel. Estimating its overall association with multimorbidity, while distinguishing travel participation from intensity, therefore requires complementary modelling approaches [8–12]. We used a closed cohort of 102,934 adults contributing 1,007,131 patient-years of linked NHS records over 2012–2021 to quantify the association between recorded multimorbidity and modelled healthcare-travel carbon. We examined participation and intensity separately, characterised the contributions of different health-care contacts, explored temporal changes in the recorded multimorbidity composition and within-category travel burden, and evaluated illustrative population and transport scenarios.

## Methods

Full methodological details are provided in the appendix (Supplementary Methods S1–S10), and the study design and analysis flow are summarised in figure 1. Reporting follows the RECORD extension of the STROBE statement for observational studies using routinely collected health data [13].

**Figure 1.**
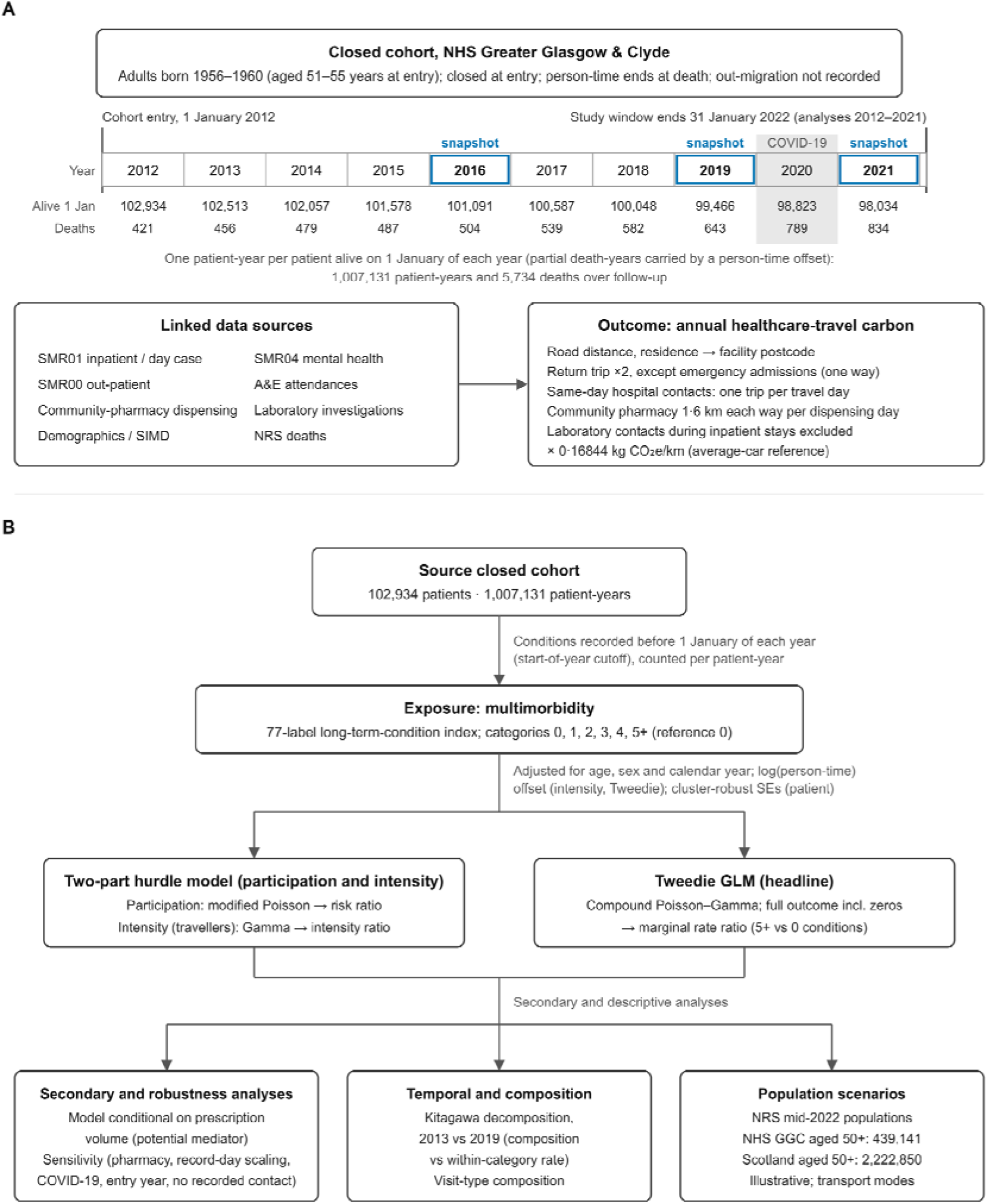
Study design and analysis flow. Study window, common to all analyses of this cohort. Adults born 1956–1960 (aged 51–55 years at entry) resident in NHS Greater Glasgow & Clyde entered the closed cohort on 1 January 2012 and were followed to 31 January 2022, with all analyses restricted to complete calendar years 2012–2021 (January 2022 contributes no contacts, deaths or person-time); the cohort was closed at entry (no in-migration) and person-time ended only at death (out-migration was not recorded). Cells show calendar years 2012–2021: the snapshot years used for cross-sectional summaries (2016, 2019 and 2021) are outlined in blue, and 2020 (COVID-19 disruption) is shaded grey. The rows give the number of patients alive on 1 January of each year (102,934 in 2012 to 98,034 in 2021) and the deaths in each year; each patient alive on 1 January contributes one patient-year, giving 1,007,131 patient-years and 5,734 deaths over follow-up (appendix table S2). Investigation travel is laboratory sampling only: the laboratory extract contains no imaging records in any year. The lower boxes list the linked data sources and the construction of the outcome: road distance from residential to facility postcode (supplied per hospital record and linked to the encounter year; investigation and emergency distances proxied by the inpatient distance; gaps filled from the patient’s own records, else the cohort median, which carried at most 2·4% of any component’s distance; appendix table S7), doubled for the return trip except for emergency admissions (one way, with an attendance followed by admission counted once), with same-day hospital contacts scaled to one average-length trip per travel day, community pharmacy fixed at 1·6 km each way per dispensing day (prescribing date used for month-end placeholder dispensing dates) and laboratory contacts during acute or psychiatric inpatient stays excluded, converted at 0·16844 kg CO□e/km (average-car reference). (B) Cohort-to-analysis flow for this paper: the exposure (number of long-term conditions from the 77-label index, counted from conditions recorded before 1 January of each year and analysed as 0, 1, 2, 3, 4 and 5 or more); the primary analyses — the two-part hurdle model (modified-Poisson participation risk ratio; Gamma intensity ratio among patient-years with travel) and the Tweedie GLM (headline marginal rate ratio), adjusted for age, sex and calendar year (log(person-time) offset in the intensity and Tweedie models) with cluster-robust standard errors; and the secondary and descriptive analyses — the model conditional on prescription volume (a potential mediator), sensitivity analyses (including the two extreme-scenario analyses that exclude or censor patients without recorded contact), the Kitagawa decomposition (2013 *vs* 2019), the visit-type composition and population scaling to NRS mid-2022 populations aged 50 years or older (NHS GGC 439,141; Scotland 2,222,850) under transport-mode scenarios. Schematic; no estimates are shown. A&E=accident and emergency. CO□e=carbon dioxide equivalent. GLM=generalised linear model. NHS GGC=NHS Greater Glasgow & Clyde. NRS=National Records of Scotland. SIMD=Scottish Index of Multiple Deprivation. SMR=Scottish Morbidity Record.

### Study design and cohort

We conducted a retrospective closed-cohort study of adults resident in NHS Greater Glasgow & Clyde (NHS GGC), aged 51–55 years at cohort entry (1 January 2012; born 1956–1960; Appendix, Supplementary Methods S1) and followed to 31 January 2022 or earlier death, with analyses restricted to complete calendar years 2012– 2021. The cohort was closed at entry (no in-migration) and person-time ended only at death, so person-time rather than head-count was the exposure unit. The unit of analysis was the patient-year: every patient contributed a record for every eligible year regardless of health-care activity, and patient-years without activity were recorded as zero distance and zero carbon. The analytic set comprised 102,934 patients, 1,007,131 patient-years and 5,734 deaths (mean 9·78 patient-years per patient).

The demographic extract held no registration or residence-end field, so out-migration could not be identified; the primary estimand was registered closed-cohort person-time. Two pre-specified scenario sensitivity analyses treated absence of records as departure: one excluded patients with no recorded contact in the decade, and the other censored every patient’s person-time 2 years after their last record, which also truncates the later person-time of patients with contact. Both condition on the outcome and are extreme scenarios, not corrections for out-migration (Supplementary Methods S1).

### Data sources, linkage and multimorbidity

Routinely collected NHS data sources provided health-care activity: out-patient attendances (SMR00), acute hospital admissions (SMR01), psychiatric hospital admissions (SMR04), emergency department attendances, laboratory investigations (SCI-Store; laboratory sampling only, as the extract contained no imaging records), community-pharmacy dispensing (PIS), and National Records of Scotland (NRS) mortality. Records were linked deterministically at patient level on a pseudonymised Community Health Index-based key within the NHS GGC Safe Haven (Supplementary Methods S2). The exposure, multimorbidity, was the count of conditions in a 77-label long-term-condition index phenotyped from ICD-10, British National Formulary (BNF) and Charlson-comorbidity codes, with evidence restricted to 2021 or earlier and onset dated to the first date on which each condition’s rule was met (Supplementary Methods S3; appendix table S1). Procedure (OPCS-4) codes never created a condition, drug routes used condition-specific drugs or required repeated dispensing, and nested labels (myocardial infarction within coronary artery disease; cancer sites within any cancer) were counted once, giving 63 counted conditions. Only conditions established before the start of each year counted, and multimorbidity was analysed as an ordered category (0, 1, 2, 3, 4 and ≥5 conditions; reference 0). This index replaced an earlier version in which procedures could create conditions and single dispensings of drugs with other uses qualified; the revision moved 30·0% of 2014–2021 patient-years to a different category (five or more conditions 10·9% to 5·4%) and, with every other step held equal, changed the ≥5 vs 0 rate ratio from 11·99 to 10·37 (Supplementary Methods S3).

### Distance and carbon

Road distances from the residential postcode to the facility postcode (routing details undocumented) were supplied with the extract for out-patient and inpatient records and linked to the year of each encounter through the record identifier; they were the patient’s own recorded distance for 99·7–99·8% of patient-years with such contacts. Investigations and emergency attendances have no recorded destination, so their distance was taken as the patient’s home-to-hospital distance for the same year’s acute hospital (SMR01) records (55–68% of patient-years with those contacts), else the patient’s own distance from other years (29–41%), else the cohort median (3– 5%; 2·2–2·4% of their distance; Supplementary Methods S4). Carbon was calculated as distance × 0·16844 kg CO□e/km, the UK Government 2021 average-car (diesel) factor per vehicle-km [14], the source used by Olsen et al [3], so every ratio was identical for distance and carbon. Distance was doubled (round trip) for all categories except emergency admissions (one way, because the patient was admitted; an emergency attendance followed by admission was counted once). Because the pharmacy used is not recorded, community-pharmacy distance was fixed at 1·6 km (1 mile, a 20-minute walk) each way per dispensing day, the distance within which 98% of the urban population of England has a community pharmacy [15], taking the prescribing date for items whose dispensing date was a month-end placeholder.

Laboratory contacts during an acute or psychiatric inpatient stay were excluded. For same-day attendance at several hospital services, hospital distance was scaled by the ratio of unique hospital travel days (including admission dates) to hospital records (‘chaining’), which treated each hospital travel day as one return trip of average length rather than a routed multi-facility journey. Alternative transport modes (electric car, bus, light rail and an emergency-arrival mode mix) were represented by swapping the emission factor.

### Statistical analyses

The headline estimate was the marginal rate ratio from a Tweedie generalised linear model (compound Poisson–Gamma distribution, log link, log(person-time) offset, power parameter profiled and then fixed) fitted to the full outcome including zeros [10,11] (Supplementary Methods S5). The margins were examined with a two-part hurdle model: a modified-Poisson participation model (log link, robust variance) yielding a risk ratio for any travel [12], and a gamma log-link intensity model among patient-years with travel yielding an intensity ratio. All models included multimorbidity category (the exposure) and were adjusted for age, sex and calendar year; the intensity and Tweedie models included a log(person-time) offset and the participation model none, so participation compared annual probabilities of any travel, with decedents’ partial final years (0·6% of patient-years) included as observed. The primary estimand was the ≥5 vs 0 Tweedie rate ratio from this minimally adjusted model, a total association rather than a causal effect. A secondary model additionally adjusted for same-year prescription volume, a plausible mediator, giving a conditional association, not a causal direct effect or a bound on one (Supplementary Methods S6). All inference used cluster-robust standard errors clustered on patient. Calibration was assessed as observed vs fitted mean carbon by multimorbidity category and by decile of fitted value. Exploratory E-values [16] are reported in the supplementary material only (Supplementary Methods S5.5).

Sensitivity analyses varied the pharmacy, chaining and inpatient-laboratory distance assumptions and the pharmacy-trip date; excluded care-home dispensing, death-years, the COVID-19 pandemic years (2020–2021), the entry year or a two-year accrual period, or non-survivors; fitted the model to non-pharmacy carbon; added Scottish Index of Multiple Deprivation (SIMD 2016) decile and its interaction with multimorbidity; and excluded or censored patients without recorded contact (Supplementary Methods S7). Because pharmacy trips are not chained, the pharmacy-trip assumption was varied over its full range (1·0 and 2·5 km, 30% home delivery, 12-trip and 6-trip caps). The source of each distance was checked (Supplementary Methods S4.10).

### Temporal decomposition and illustrative population scenarios

An exploratory, descriptive Kitagawa decomposition [17] separated the change in mean annual carbon between two years into a multimorbidity-composition effect and a within-category rate effect (Supplementary Methods S8). Illustrative population scenarios applied the cohort mean carbon per patient-year to NRS mid-2022 general populations aged 50 years or older (NHS GGC 439,141; Scotland 2,222,850) under each transport-mode scenario. These are scenario arithmetic, not estimates, and carry no interval (Supplementary Methods S9). Analyses used R with the statmod, tweedie, sandwich and EValue packages.

## Results

### Cohort characteristics

The closed cohort contributed 1,007,131 patient-year observations, declining from 102,934 patients at the start of 2012 to 98,034 at the start of 2021 (95·2% retained; 5,734 cumulative deaths by the end of 2021; appendix table S2). Across the decade, the fixed cohort accumulated recorded conditions (mean count 0·12 in 2012, 1·55 in 2021), reflecting record accumulation as well as new disease, and whole-cohort mean modelled average-car-reference carbon rose from 8·59 kg CO□e per patient-year in 2012 to 11·13 in 2021, with participation (any travel) rising from 65·6% to 68·9% (appendix figure S1). Overall, 32·3% of patient-years had no travel. In 2021, mean annual carbon rose monotonically across multimorbidity categories, from 2·76 kg CO□e per patient-year for people with no conditions to 31·44 for those with five or more (table 1; other years in appendix table S3), with travel-generating visits (2·6 to 36·9) and dispensed drugs (0·96 to 14·15) rising in parallel. Recorded conditions in the entry year (2012) were under-ascertained relative to health-care activity, because conditions are ascertained cumulatively from the records accrued during follow-up, so 2012 is not a like-for-like comparison with later years; the direction of any resulting bias in the gradient is uncertain (appendix S10).

**Table 1.** Cohort characteristics by multimorbidity category, 2021 snapshot.

| **Number of long-term conditions** | **Patient-years** | **Mean age (years)** | **Female (%)** | **Mean dispensed drugs** | **Mean travel distance (km per PY)** | **Mean travel carbon (kg CO□e per PY)** | **Mean travel-generating visits** |
|---|---|---|---|---|---|---|---|
| 0 | 41,929 | 62·9 | 46·5 | 0·96 | 16·4 | 2·76 | 2·6 |
| 1 | 19,167 | 62·9 | 49·2 | 3·93 | 60·4 | 10·17 | 11·0 |
| 2 | 13,622 | 62·9 | 50·9 | 6·19 | 89·3 | 15·04 | 16·4 |
| 3 | 8,723 | 63·0 | 53·7 | 8·32 | 113·1 | 19·05 | 21·6 |
| 4 | 5,783 | 63·0 | 54·4 | 10·40 | 135·7 | 22·86 | 26·7 |
| 5+ | 8,810 | 63·1 | 55·6 | 14·15 | 186·7 | 31·44 | 36·9 |
| All | 98,034 | 62·9 | 49·6 | 4·66 | 66·1 | 11·13 | 12·4 |

Descriptive means per patient-year over all cohort members alive in 2021, with patient-years without travel included as zero; no model. Travel distance is total annual modelled road distance including return legs (emergency admissions one way); carbon = distance × 0·16844 kg CO□e/km (average-car reference). Age is calendar year minus birth year. The number of long-term conditions counts conditions from the 77-label index (63 counted conditions) recorded before the start of the year. Multimorbidity categories reflect recorded conditions, which accumulate with record history as well as with new disease, so movement between categories over time is not incidence of clinical multimorbidity. Baseline (2012), 2016 and 2019 snapshots, whole-cohort characteristics by year and ethnicity completeness are given in appendix table S3. PY=patient-year. CO□e=carbon dioxide equivalent.

### Multimorbidity and travel carbon (primary analysis)

For ≥5 vs 0 conditions, the adjusted Tweedie rate ratio was 10·72 (95% CI 10·50– 10·95; table 2). In the separately fitted two-part models, the participation risk ratio was 2·35 (2·33–2·37) and the intensity ratio 4·60 (4·51–4·70): on average, people with five or more conditions were 2·3 times as likely to travel and, when travelling, covered 4·6 times the distance. The adjusted association increased monotonically across multimorbidity categories: Tweedie rate ratios were 3·39, 4·96, 6·47, 7·86 and 10·72 for one to five or more conditions (table 2; appendix figure S2, table S4). Observed and fitted mean carbon agreed to within 1% in every multimorbidity category (ratios 0·97–1·07 across deciles of fitted value; appendix S5.6).

**Table 2.** Multimorbidity and annual healthcare-travel carbon: participation, intensity and Tweedie associations (reference: no long-term conditions)

| **Number of long-term conditions** | **Participation risk ratio (95% CI)** | **Intensity ratio (95% CI)** | **Tweedie rate ratio (95% CI)** |
|---|---|---|---|
| 0 | 1 (reference) | 1 (reference) | 1 (reference) |
| 1 | 2·16 (2·14–2·17) | 1·58 (1·56–1·60) | 3·39 (3·35–3·44) |
| 2 | 2·27 (2·26–2·29) | 2·19 (2·16–2·23) | 4·96 (4·89–5·04) |
| 3 | 2·31 (2·30–2·33) | 2·82 (2·77–2·86) | 6·47 (6·36–6·58) |
| 4 | 2·34 (2·32–2·36) | 3·38 (3·32–3·45) | 7·86 (7·71–8·01) |
| 5+ | 2·35 (2·33–2·37) | 4·60 (4·51–4·70) | 10·72 (10·50–10·95) |

1,007,131 patient-years; the intensity model was fitted to 681,957 patient-years with travel. Participation: modified-Poisson model (log link, robust variance) for any travel in the year, reported as a risk ratio. Intensity: Gamma log-link model for distance among patient-years with any travel. Tweedie: compound Poisson–Gamma model on the full outcome including zeros (profiled power p=1·433), giving the headline marginal rate ratio. Participation and intensity ratios come from separately fitted conditional models and are reported as model-based associations for each margin; their product (10·82 for 5+ *vs* 0) is not an exact decomposition of the marginal Tweedie rate ratio (10·72). All models adjusted for age, sex and calendar year; the intensity and Tweedie models included a log(person-time) offset and the participation model none; 95% CIs are cluster-robust on patient. Ratios are identical on the distance and carbon scales. Exploratory E-values are in appendix table S4. Secondary model additionally adjusted for annual prescription volume (a contemporaneous potential mediator; the estimate is an association conditional on prescription volume, not a causal direct effect), 5+ *vs* 0: participation risk ratio 1·05, intensity ratio 2·61, Tweedie rate ratio 2·85 (2·78–2·93); full estimates in appendix table S4. Patients without recorded contact (scenario sensitivity analyses under extreme assumptions about these patients; they condition on the outcome and are not corrections), 5+ *vs* 0 Tweedie rate ratio: excluding the 20,000 patients with no recorded contact in 2012–2021 (807,385 patient-years), 6·65 (6·51–6·79); censoring person-time 2 years after each patient’s last record (790,350 patient-years), 6·34 (6·21–6·48).

When annual prescription volume (the number of distinct products dispensed in the year) was added to the model, the ≥5 vs 0 Tweedie rate ratio fell from 10·72 to 2·85 (2·78–2·93). People with more conditions receive more prescriptions, and modelled pharmacy travel is derived from the same dispensing records, so much of the gradient accompanies prescribing and its associated contacts, partly by construction. This is a conditional association, not an estimate of how much of the association is explained by prescribing.

### Patients without recorded contact

Of the 102,934 patients, 20,000 (19·4%; 199,746 patient-years) had no recorded health-care contact in 2012–2021 (zero carbon and no recorded conditions throughout). Excluding them lowered the ≥5 vs 0 conditions rate ratio to 6·65 (6·51– 6·79), and censoring each patient’s person-time 2 years after the last record lowered it to 6·34 (6·21–6·48); the participation risk ratio fell to 1·45 and 1·37, while the intensity ratio was unchanged (4·60). Both are extreme scenarios that condition on the outcome, not corrections; actual migration status is unknown.

### Differences by sex

Across all follow-up years, the gradient followed a similar slope in women and men, with women modestly higher at every level (five or more conditions: women 33·87 vs men 31·41 kg CO□e per patient-year; no conditions: 4·58 vs 3·54; figure 2). The proportion of patient-years with any travel exceeded 95% for two or more conditions and 97% for three or more in both sexes, so at higher multimorbidity the differences between people lay in how much they travelled (travel intensity) rather than whether they travelled (participation).

**Figure 2.**
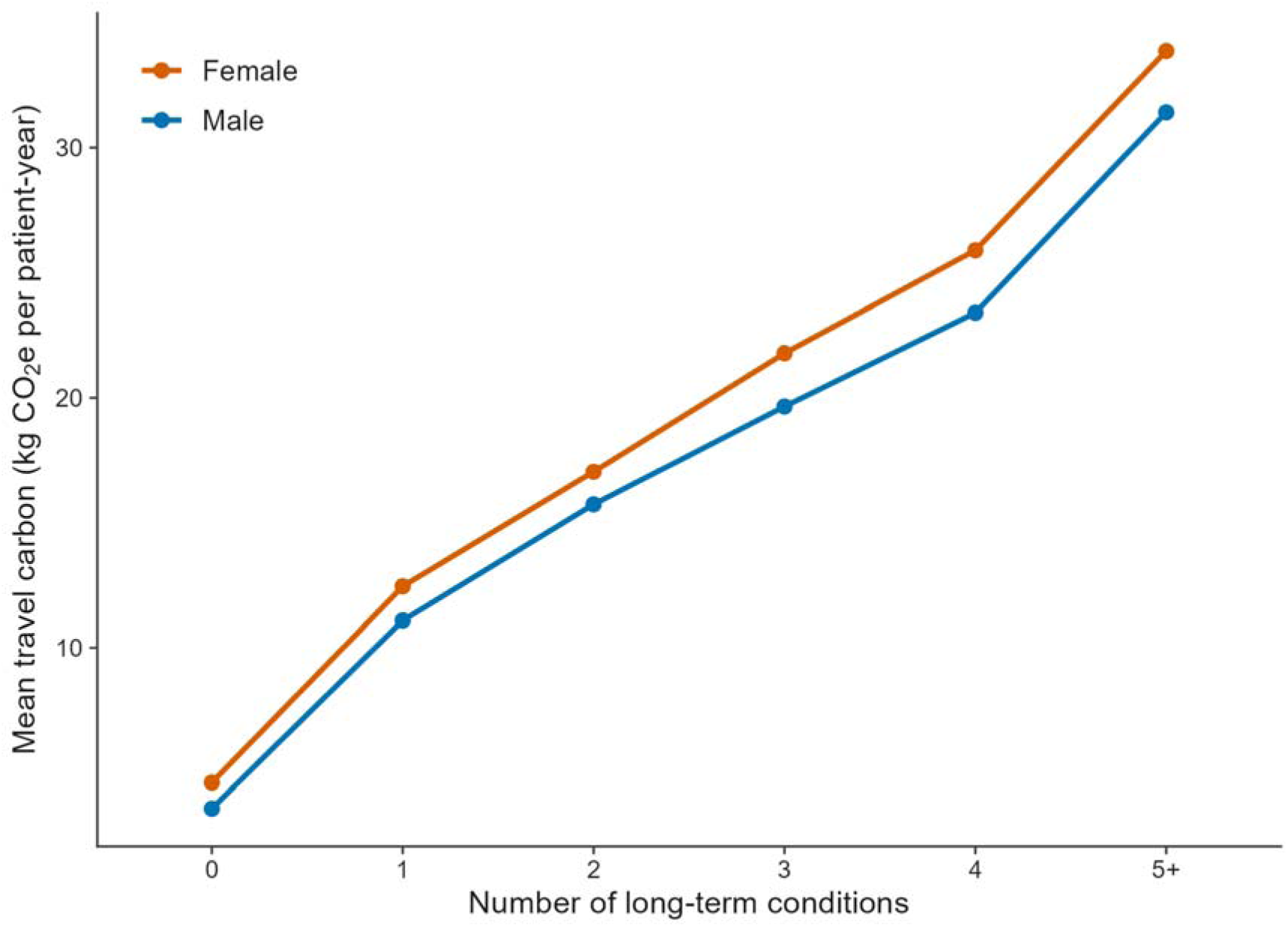
Mean annual healthcare-travel carbon by number of long-term conditions, in women and men. Mean healthcare-travel carbon (kg CO□e per patient-year, y-axis) by number of long-term conditions (0, 1, 2, 3, 4, 5 or more; x-axis), plotted separately for women (497,050 patient-years) and men (510,081 patient-years) across all patient-years of follow-up, with patient-years without travel included as zero. Points are unadjusted descriptive category means; no confidence intervals are shown, because simple standard errors would ignore the repeated patient-years of each patient (adjusted estimates with patient-clustered CIs are in table 2). Mean carbon for five or more conditions was 33·87 (women) and 31·41 (men) kg CO□e per patient-year, and for no conditions 4·58 and 3·54. The adjusted contrast (5+ *vs* 0 Tweedie rate ratio 10·72, 95% CI 10·50–10·95) is reported in table 2. CO□e=carbon dioxide equivalent.

### Visit-type composition

Travel carbon was predominantly associated with routine and repeated care rather than acute care (figure 3). Community pharmacy contributed 4·25 of the 9·78 kg CO□e per patient-year (43·5% of the analysed total) and hospital-based contacts contributed the remaining 5·52 kg (56·5%); this share depended on the modelled pharmacy-trip assumption (about 32–55% across the pharmacy-distance, home-delivery and 12-trip-cap analyses; appendix S4.6). Non-pharmacy carbon rose from 2·49 kg CO□e per patient-year with no conditions to 18·21 with five or more (7·3-fold, unadjusted, against 8·1-fold for total carbon; appendix table S5), and its adjusted ≥5 vs 0 rate ratio was 9·38 (9·09–9·69). Counted contact by contact before same-day scaling (appendix table S5, panel E), community pharmacy, investigations and outpatient attendance accounted for 40·2%, 27·3% and 22·2% (about 90% together) of the unscaled total of 10,664 t, against 9,846 t after scaling. Hospital records outnumbered hospital travel days in 7·0% of patient-years with no conditions and 52·3% with five or more (appendix figure S3), partly reflecting several records per attendance. The pharmacy-trip assumption remained the largest lever on the headline magnitude: capping pharmacy trips at 12 or 6 per year lowered the ≥5 vs 0 Tweedie rate ratio to 8·24 and 7·94.

**Figure 3.**
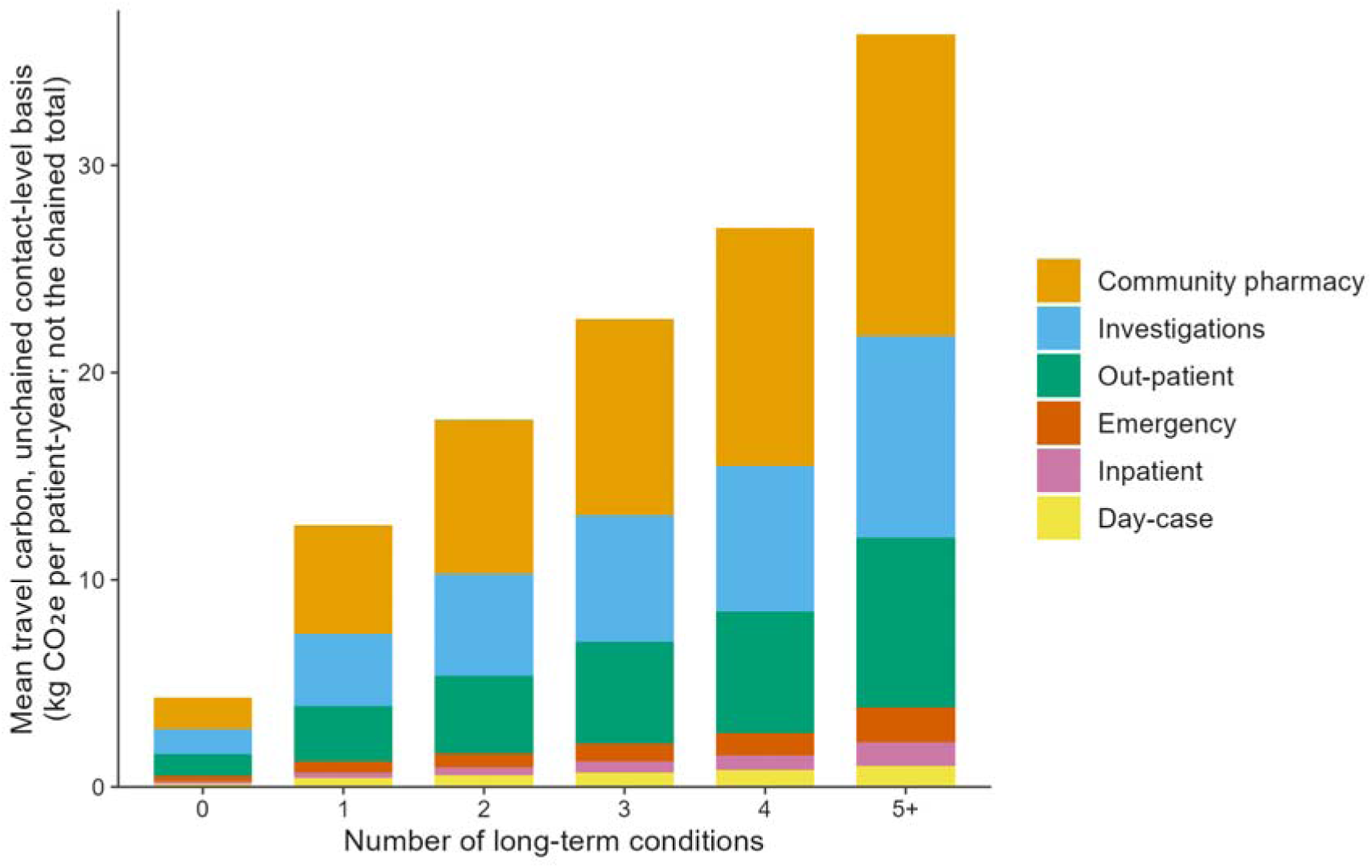
Visit-type composition of healthcare-travel carbon (per-contact basis) by number of long-term conditions. Stacked bars show mean healthcare-travel carbon per patient-year (kg CO□e, y-axis) attributable to each visit type — community pharmacy, investigations, out-patient, emergency, inpatient and day-case — by number of long-term conditions (x-axis), across all patient-years of follow-up. Values are descriptive and computed per contact with the outcome’s own rules (inpatient-stay laboratory contacts excluded; one leg for an admitted emergency attendance) but before the same-day scaling of hospital distance, because a scaled journey cannot be attributed to a single visit type. Their absolute levels therefore sum to 10,664 t against the analysed 9,846 t (appendix table S5). Cohort-wide shares of the unscaled contact-level total (10,664 t): community pharmacy 40·2%, investigations 27·3%, out-patient 22·2%, emergency 4·6%, day-case 3·2%, inpatient 2·5% (the three routine categories 89·7%). Community-pharmacy distance is fixed at 1·6 km each way per dispensing day and is not scaled, so, under the modelled assumption of one dedicated trip per dispensing day, pharmacy carries 43·5% of the analysed total (4·25 of 9·78 kg CO□e per patient-year); the share ranged from about 32% to 55% across the pharmacy-distance, home-delivery and 12-trip-cap analyses, and the pharmacy-trip assumption is the largest sensitivity lever (appendix table S6). CO□e=carbon dioxide equivalent.

### Temporal decomposition

Mean annual carbon rose from 8·59 kg CO□e per patient-year in 2012 to 11·05 in 2019, fell to 9·63 in 2020 during the COVID-19 pandemic, and recovered to 11·13 in 2021 (figure 4A). Between 2013 and 2019 (change +2·18 kg CO□e per patient-year), the Kitagawa components were +6·05 for multimorbidity composition and −3·87 for the within-category rate (figure 4B). The always-alive sub-cohort (97,200 patients) tracked the full-cohort trend (figure 4A) and gave a similar decomposition (composition +5·89, rate −3·47, net +2·42), so mortality selection was unlikely to explain the trend; the 2016–2021 comparison showed the same pattern (+2·56, −1·19, net +1·38; Supplementary Methods S8). The components are exploratory accounting quantities, not disease-progression or efficiency effects, because cumulative ascertainment changes the clinical make-up of each category over time.

**Figure 4.**
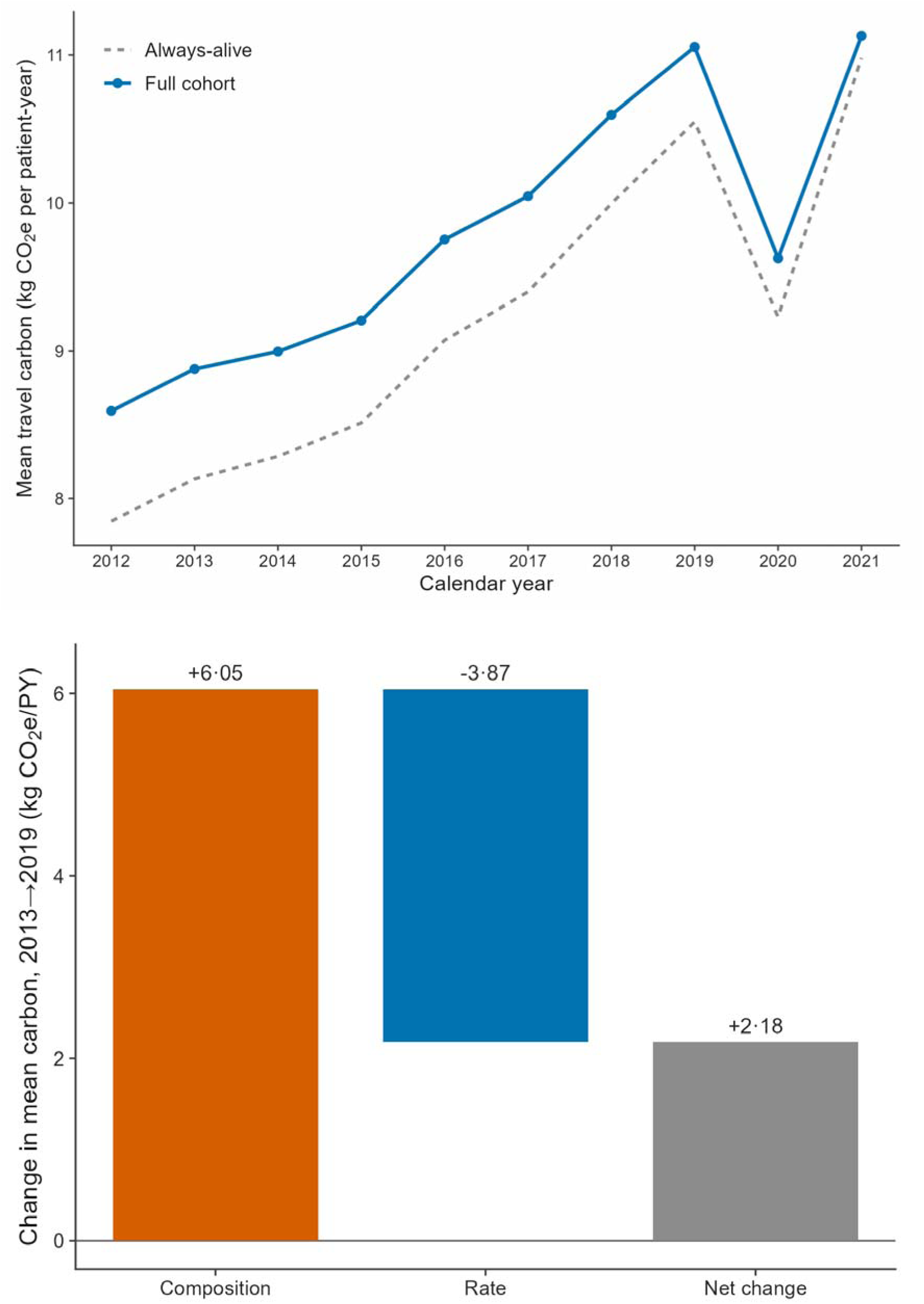
Temporal trend and decomposition of mean annual healthcare-travel carbon. Top: Mean healthcare-travel carbon (kg CO□e per patient-year, y-axis) by calendar year (x-axis), 2012–2021, for the full cohort (solid line with points) and the always-alive subcohort of 97,200 patients who survived to the end of follow-up (dashed line), a check of whether mortality selection explains the trend. The 2012 point (cohort entry) is affected by baseline data accrual: recorded conditions in the entry year are under-ascertained relative to later years, so it is not a like-for-like comparison with later years; it is shown to display the full decade and is excluded from panel B. The 2020 fall (9·63 kg CO□e per patient-year) coincides with COVID-19 disruption to in-person care. Bottom: Exploratory, descriptive Kitagawa decomposition of the 2013–2019 change in mean carbon (+2·18 kg CO□e per patient-year, grey) into a multimorbidity-composition effect (shift in the distribution of the number of conditions, +6·05, orange) and a within-category rate effect (change in carbon within categories, −3·87, blue), which sum to the observed change. Comparison years avoid the entry year and the COVID-19 period. Components are descriptive point decompositions without uncertainty intervals; because conditions are ascertained cumulatively over follow-up, the two components should be read together rather than as separate causal effects. The laboratory extract contains no imaging records in any year, so neither the trend nor the decomposition is affected by changing imaging capture (appendix table S7). CO□e=carbon dioxide equivalent.

### Sensitivity analyses

Across the other sensitivity analyses (appendix table S6), the participation risk ratio was 2·23–2·45 and the Tweedie rate ratio lay between 10·36 and 11·83, except for the pharmacy-trip caps, non-pharmacy carbon and the analyses of patients without recorded contact (above); dating every pharmacy trip by its dispensing date gave 10·37. After a two-year accrual period (2012–2013 excluded; 801,684 patient-years) the rate ratio was 10·95 (10·72–11·19; appendix S10). In the model adding SIMD decile and its interaction with multimorbidity (997,039 patient-years with a recorded decile), the ≥5 vs 0 rate ratio was 10·37 (10·02–10·72) in the most-deprived decile and 10·3–12·7 across deciles, so area deprivation did not materially attenuate the association. Illustrative population scenarios, which are not measured national totals, are given in appendix table S5.

## Discussion

In this closed cohort of more than one million patient-years, people with five or more recorded long-term conditions had an approximately 11-fold higher adjusted modelled travel-carbon rate than those with none. The gradient persisted after excluding the initial data-accrual period, for non-pharmacy travel and after allowing for deprivation. Its magnitude depended on the pharmacy-trip assumption and on the one in five patients with no recorded contact, under whose extreme scenarios it was about six-fold. The association was greater for travel intensity among those who travelled than for the likelihood of any travel, suggesting that the cumulative burden of repeated health-care interactions was particularly important.

Our study extends the established link between multimorbidity and higher health-care use [6] by relating accumulating recorded conditions to a decade of patient-level travel, distinguishing the likelihood of travel from its intensity, and characterising the contribution of recurrent contacts: routine pharmacy, investigation and out-patient contacts made up most of the contact-level total. Previous studies have modelled hospital travel for selected conditions [3] or estimated national emissions from reported health-care journeys [7], and a global assessment has compared health-care carbon footprints across population groups [18]; these quantify total emissions but cannot link them to individual morbidity over time and across services.

These findings have implications for the organisation of care for people with multiple long-term conditions. Although recurrent contacts may be clinically necessary, their organisation determines how often patients must travel. Consolidating appointments and investigations, providing diagnostics closer to home and redesigning medicines supply could reduce or replace patient journeys (for example, through consolidated home delivery of medicines), and lower-carbon transport would cut the emissions of those that remain: in illustrative scenarios the same modelled journeys would emit about 30% less by bus, 70% less by battery-electric car and 83% less by light rail (appendix S4.7), although actual transport modes were not recorded. These benefits remain unproven, particularly where travel is inferred rather than observed, and must be evaluated alongside clinical outcomes, accessibility, equity and the emissions of replacement services, not pursued through reductions in clinically necessary care.

### Limitations

The principal limitation was that healthcare-travel carbon was modelled from recorded activity and estimated distances rather than measured journeys. The routing and postcode-centroid precision of supplied distances were undocumented; investigation and emergency distances relied on hospital-distance proxies, with the cohort median used for 2·2–2·4% of their distance (appendix table S7); and same-day hospital travel was approximated as one average-length journey per travel day. The laboratory extract contained no imaging records in any year, so imaging travel was not captured and investigation travel is laboratory sampling only (appendix S4.3). Virtual consultations could not be distinguished from recorded out-patient attendances. The reference factor assumed average-car travel for every contact, with tailpipe emissions only, and did not reflect actual transport modes, vehicle occupancy or separate journeys by carers; emergency department arrival mode, the only recorded mode, slightly attenuated the descriptive ≥5 vs 0 ratio (8·1 to 7·6; appendix S4.9), and routine-care modes, including pharmacy collection, were not recorded.

Community-pharmacy travel was the largest source of structural uncertainty. Each dispensing day was assigned a dedicated, unchained return journey of 1·6 km each way, although dispensing records cannot establish whether medicines were delivered, collected by carers or obtained during other journeys. This may substantially overestimate pharmacy travel, its share and its association with multimorbidity; the gradient persisted under alternative assumptions, but the true number and distance of pharmacy journeys, and the potential savings from redesigning medicines supply, require observed travel.

Out-migration was not recorded; the extreme scenarios for the one in five patients without recorded contact condition on the outcome, and their migration status is unknown.

Conditions were identified from hospital diagnosis codes, which are subject to national data-quality assurance against case records, and from dispensing codes (procedure codes only corroborated a condition); the condition definitions themselves were not validated against clinical records in this study. Because dispensing records contributed to both condition ascertainment and modelled pharmacy travel, and hospital diagnoses were recorded during health-care contacts, part of the association may arise from shared data sources; the non-pharmacy gradient (adjusted rate ratio 9·38) shows that the relationship is not confined to the pharmacy component but does not remove this dependency, and a phenotype independent of dispensing was not evaluated. Conditions were under-ascertained at cohort entry and accumulated through recording as well as disease onset (appendix S10); coding practice and health-care delivery changed over the decade, including during COVID-19; and the pooled rate ratio averages a ≥5 vs 0 contrast that varied by calendar year (appendix S7).

Finally, the study was observational and residual confounding cannot be excluded; determinants of health-care use and travel other than area deprivation were not fully measured. Calibration was close by multimorbidity category (observed/fitted 0·994– 1·003) but was not assessed by year, and the participation model estimates pooled relative associations rather than individual probabilities. The narrow confidence intervals reflect statistical uncertainty conditional on the models, not uncertainty in phenotyping, journey assumptions or emission factors. Primary-care consultations were not available, ethnicity was recorded for only 46% of the cohort and was not analysed, and the cohort comprised adults from five birth years in an urban Scottish health system, limiting generalisability.

## Conclusion

Recorded multimorbidity is strongly associated with modelled healthcare-travel carbon, with a larger relative association for travel intensity than for participation and a substantial contribution from recurrent routine care. These findings support incorporating environmental sustainability into multimorbidity-oriented service design, particularly through coordinated appointments, more accessible diagnostics, redesigned medicines supply and lower-carbon transport. The potential benefits require evaluation using observed journeys and net emissions, alongside clinical outcomes and equitable access, without compromising necessary care.

## Supporting information

STROBE/RECORD Checklist

## Data Availability

Individual participant data will not be made available by the authors. Patient-level records are held within the NHS Greater Glasgow & Clyde Safe Haven; approved researchers can apply for access to the NHS GGC Safe Haven, subject to information-governance approval. The aggregate, non-disclosive results underlying every table and figure will be available with publication, without restriction, in the supplementary appendix and at Zenodo (https://doi.org/10.5281/zenodo.23889450), together with related documents in the code package: machine-readable condition definitions, a description of the source-data fields used, and the analysis and figure code (see Code availability).

## Contributors

SP contributed to the conceptualisation, data curation, formal analysis, and writing of the original draft. KJ contributed to the analytical methodology. SP, KJ, SL, ERR and JPP contributed to the review and editing. All authors contributed to interpretation, revised the manuscript critically and approved the final version. SP and ERR accessed and verified the underlying data. All authors accept responsibility for the decision to submit. SP is the guarantor.

## Code availability

Complete R analysis scripts are planned for deposit in a public code repository on publication. The code package will include scripts executed within the Safe Haven, machine-readable condition definitions, disclosure-checked aggregate result tables, and scripts for regenerating figures and checking reported statistics. The patient-level analysis scripts require access to the governed data environment and cannot be executed independently outside it. Figure-generation and verification scripts will operate on aggregate data only and will contain no patient-level information.

## Ethics

The study was approved by the NHS GGC Local Privacy Advisory Committee (IRAS 321198; REC 22/WS/1063). Data were de-identified before access and individual consent was not required. Only aggregate, non-disclosive outputs left the Safe Haven.

## Patient and Public Involvement

Patients and members of the public were not involved in the design, conduct, reporting or dissemination of this research.

## Declaration of generative AI and AI-assisted technologies

During the preparation of this manuscript, generative AI tools were used to improve grammar, clarity, readability, and language, and to assist in refining and optimising analytical code. The research questions, study design, analytical strategy, and interpretation of findings were developed by the authors. All AI-assisted code and manuscript content were reviewed, verified, and revised as appropriate by the authors, who take full responsibility for the accuracy, integrity, and content of the published work.

## Abbreviations

BNF: British National Formulary
CI: confidence interval
CO□e: carbon dioxide equivalent
MLTC: multiple long-term conditions (count category 0 to 5+)
NHS GGC: NHS Greater Glasgow & Clyde
NRS: National Records of Scotland
PY: patient-year
RR: risk ratio
SIMD: Scottish Index of Multiple Deprivation

## Supplementary figures

**Figure S1.**
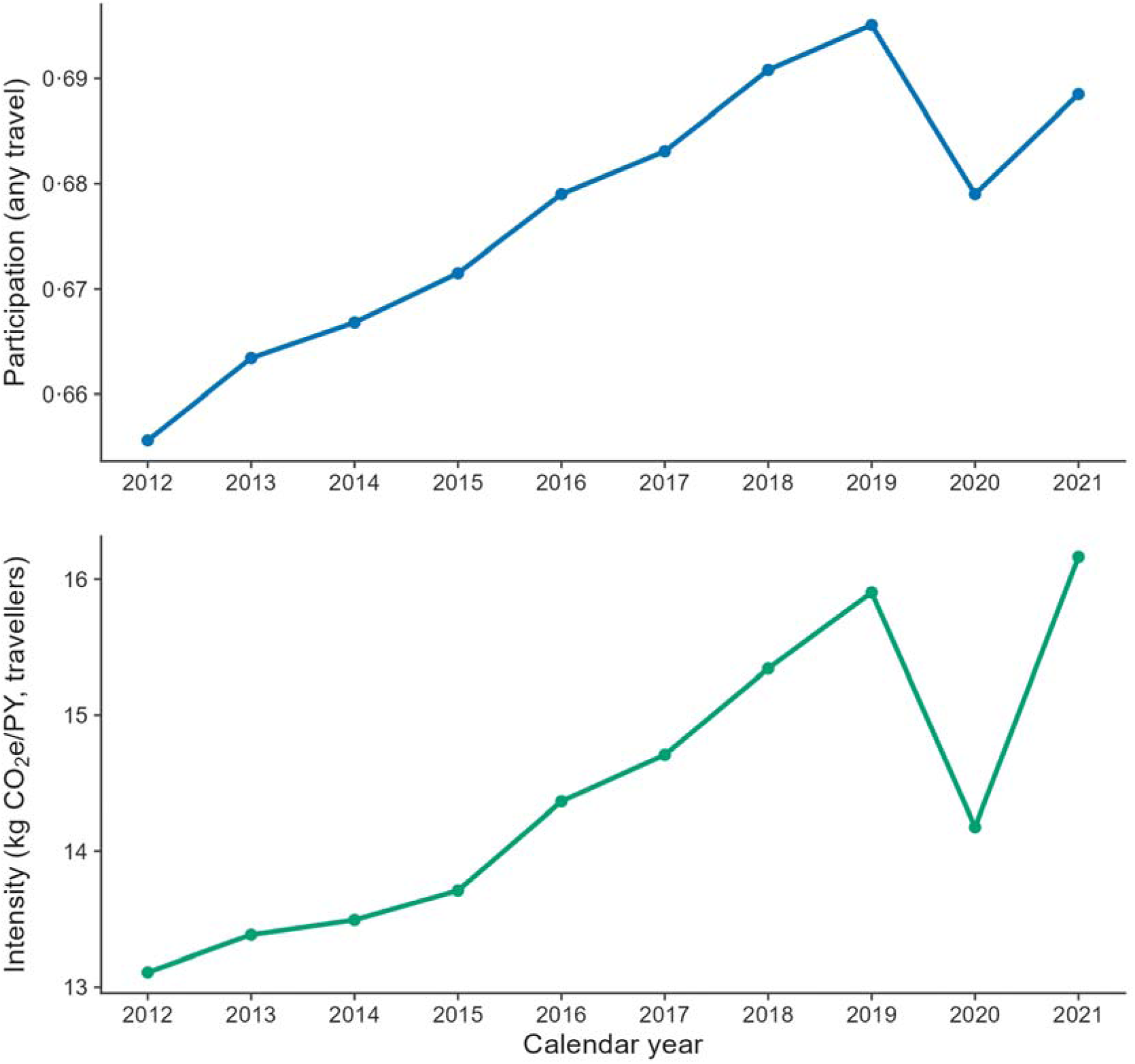
Participation and intensity of healthcare travel by calendar year. Top: participation — proportion of patient-years with any travel-generating contact (y-axis) — by calendar year (x-axis), 2012–2021. Bottom: intensity — mean healthcare-travel carbon among patient-years with any travel (kg CO□e per patient-year, y-axis). Whole cohort, all patient-years in each year; descriptive, no intervals. Participation rose from 0·656 (2012) to 0·695 (2019), fell to 0·679 in 2020 and was 0·689 in 2021; intensity rose from 13·11 to 15·90 kg CO□e per patient-year (2012–2019), fell to 14·18 in 2020 and was 16·16 in 2021. The product of participation and intensity equals the mean carbon in each year. The 2012 values are affected by baseline data accrual. CO□e=carbon dioxide equivalent.

**Figure S2.**
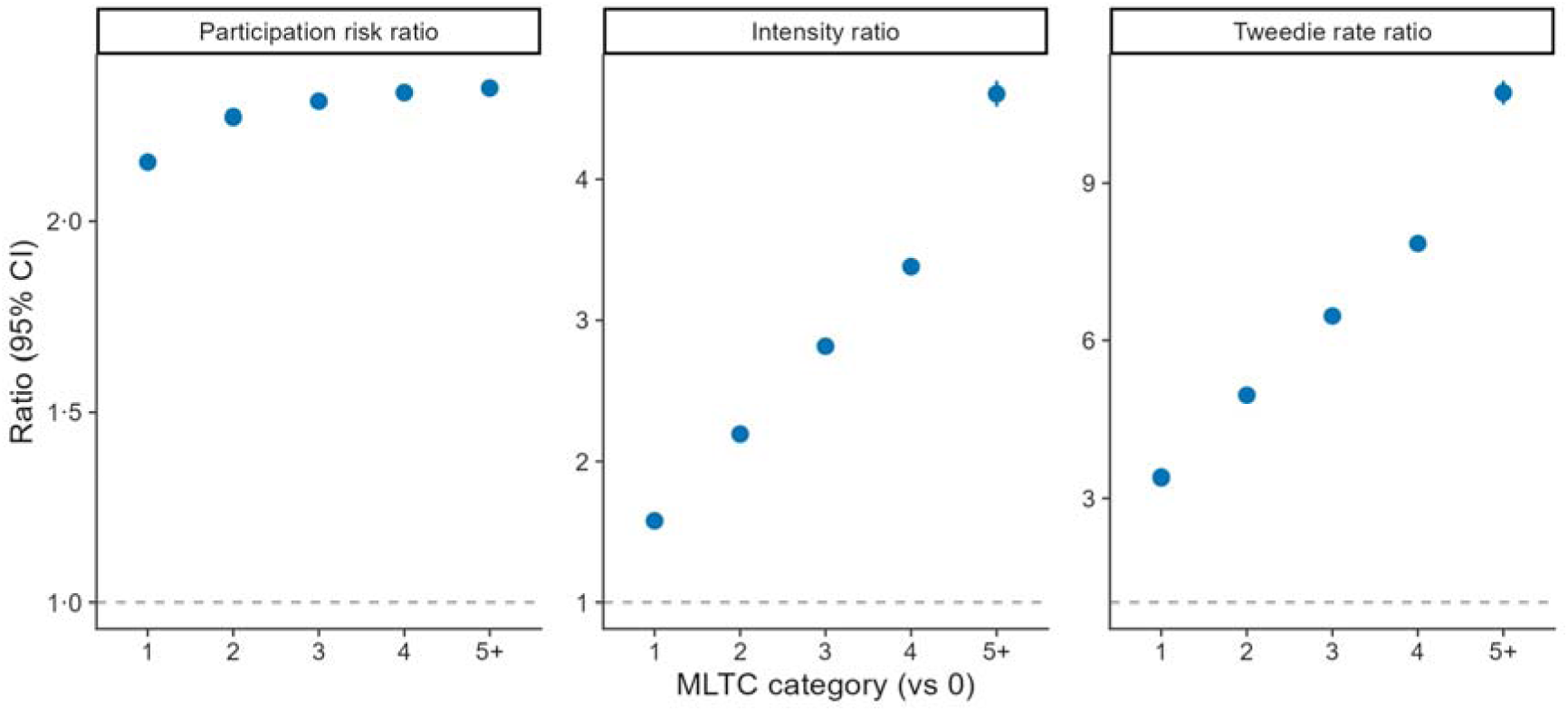
Two-part and Tweedie estimates of the association between number of long-term conditions and healthcare-travel carbon. Adjusted ratios (y-axis; separate scale per panel) for one, two, three, four and five or more long-term conditions *vs* none (x-axis): left, participation risk ratio (modified-Poisson model for any travel); centre, intensity ratio (Gamma log-link model for distance among patient-years with travel); right, Tweedie marginal rate ratio (compound Poisson–Gamma model on the full outcome, profiled power p=1·433). All models adjusted for age, sex and calendar year; the intensity and Tweedie models included a log(person-time) offset and the participation model none; points are estimates and vertical bars are cluster-robust 95% CIs, which are narrower than the plotting symbols. Dashed line, ratio of 1. 1,007,131 patient-years. Values are listed in table 2 and appendix table S4.

**Figure S3.**
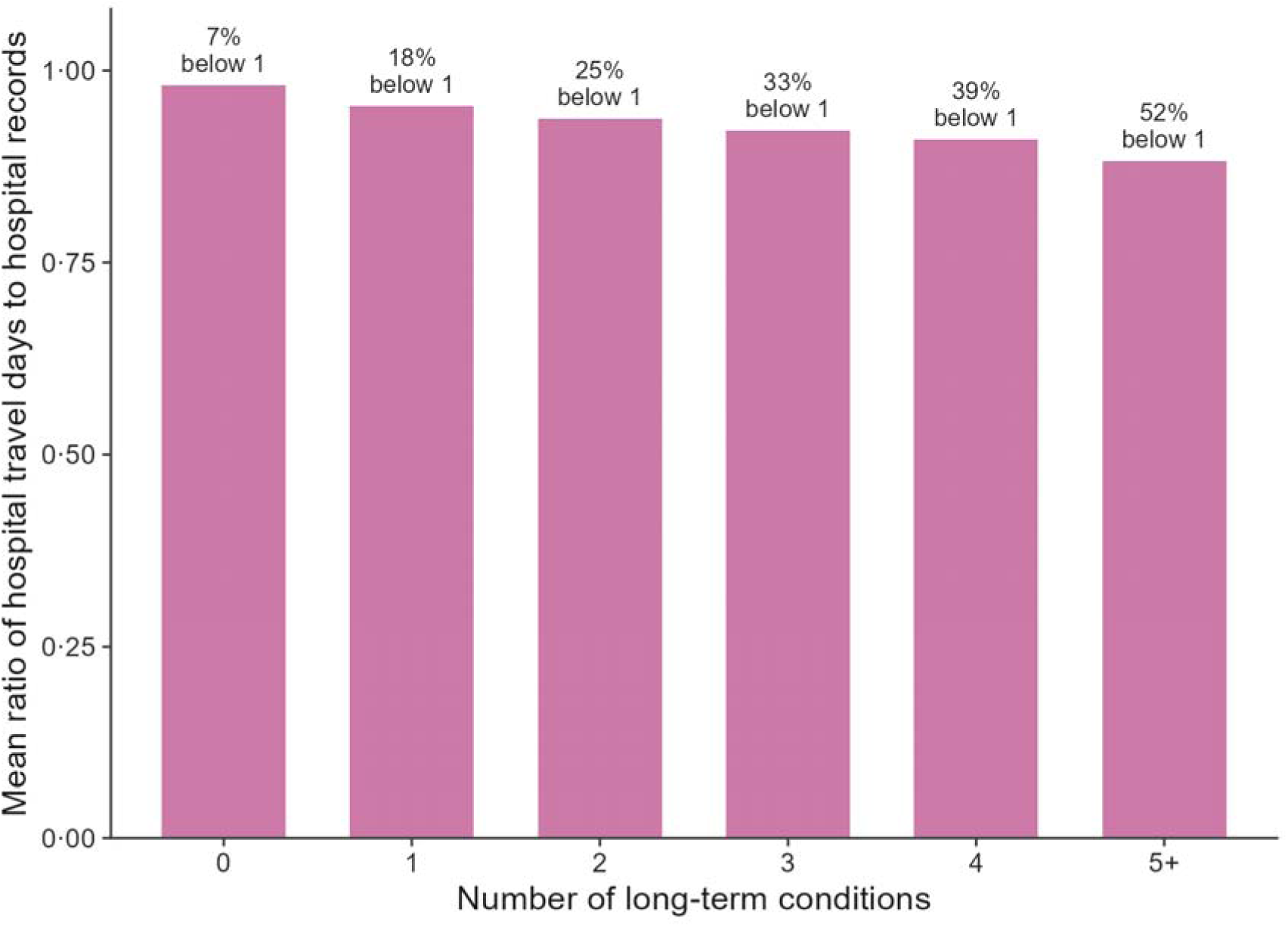
Hospital record-to-travel-day ratio by number of long-term conditions. Bars show the mean chaining ratio (unique hospital travel days, including admission dates, ÷ hospital records, capped at 1; y-axis) by number of long-term conditions (x-axis), across all patient-years; labels give the percentage of patient-years with a ratio below 1. A ratio below 1 means more hospital records than travel dates; it partly reflects several records per attendance and records without a matched travel date, so it does not show that patients combined separate appointments. The ratio scales hospital distance for same-day attendance at several services; community pharmacy is not chained. Patient-years without hospital contact are assigned a ratio of 1, which dominates the no-condition category. Mean ratio 0·98 with no conditions (7·0% of patient-years with a ratio below 1), falling to 0·88 with five or more (52·3%). Chaining is inferred from same-day co-occurrence and cannot distinguish intentional from coincidental consolidation.

