## Supplementary Appendix for "The healthcare-travel carbon burden of multimorbidity in secondary care, investigations and community dispensing: a closed-cohort study of one million patient-years in NHS Greater Glasgow & Clyde"


---

### Contents



**Supplementary Methods ... 2**

- S1. Study design, setting, analysis population and approvals ... 2
- S2. Data sources and linkage ... 2
- S3. Multimorbidity phenotyping ... 3
- S4. Distance estimation, visit categories and carbon calculation ... 3
- S5. Statistical framework: two-part hurdle and Tweedie generalised linear models ... 5
- S6. Prescription volume: primary and prescription-volume-conditioned models ... 6
- S7. Sensitivity analyses ... 6
- S8. Kitagawa temporal decomposition (exploratory, descriptive) ... 7
- S9. Illustrative population scenarios and transport scenarios ... 7
- S10. Data quality and design features ... 7

**Supplementary Tables ... 9**

- Table S1. Phenotype rules for every condition label in the multimorbidity index ... 9
- Table S2. Cohort attrition and annual summaries, 2012–2021 ... 14
- Table S3. Cohort characteristics by multimorbidity category and snapshot year, whole-cohort characteristics, and ethnicity completeness ... 15
- Table S4. Model estimates for the association between number of long-term conditions and healthcare-travel carbon, calibration, and the revision of the multimorbidity index ... 17
- Table S5. Illustrative population scenarios and transport-mode scenarios ... 19
- Table S6. Sensitivity analyses for the 5+ *vs* 0 contrast ... 21
- Table S7. Additional checks: source of component distances, and imaging records by year ... 22

**Supplementary Figures ... 23**

- Figure S1. Participation and intensity of healthcare travel by calendar year ... 23
- Figure S2. Two-part and Tweedie estimates of the association between number of long-term conditions and healthcare-travel carbon ... 24
- Figure S3. Hospital record-to-travel-day ratio by number of long-term conditions ... 25

**References ... 26**

### Supplementary Methods

#### S1. Study design, setting, analysis population and approvals

This is a closed retrospective cohort of adults resident in NHS Greater Glasgow & Clyde (NHS GGC) born 1956–1960 — aged 51–55 years by exact age at cohort entry on 1 January 2012 — followed to 31 January 2022. Eligibility (aged 51 years and above at cohort entry) was applied by the Safe Haven to the true date of birth, but dates of birth were released to the research team only in obfuscated form for disclosure control. As a result, 135 cohort members (0·13%) carry a released birth year of 1961; they meet the eligibility criterion on their true date of birth and were retained, consistent with the rule of no post-extraction exclusions. They contribute about 0·13% of person-time. Age in all tables and models is calendar year minus year of birth (the age attained during the calendar year), which is one year above exact age at the 1 January 2012 index; on this convention the cohort was aged 52–56 years in 2012 (51 for the 135 members with a released birth year of 1961) (mean 53·9, SD 1·4). The entry-age window is inherited from the demographic register (Community Health Index-based ascertainment); no further inclusion or exclusion criteria were applied. The cohort is closed at entry (no in-migration) and person-time ends only at death. The study window was defined to 31 January 2022, but all analyses use complete calendar years 2012–2021: contacts, deaths and person-time after 31 December 2021, including January 2022, are not included, which is why no table has a 2022 row and why the yearly patient-years sum to 1,007,131. Denominators therefore fall across follow-up, and person-time, not head-count, is the exposure unit. The analytic set comprised 102,934 patients, 1,007,131 patient-years (patient-year records: a decedent’s final year is one record, weighted in the models by the fraction of the year alive) and 5,734 deaths (mean 9·784 patient-years per patient). Cross-sectional summaries use three snapshot years — 2016, 2019 and 2021 — chosen to straddle the COVID-19 disruption without making 2020 a primary snapshot.

**Analysis population and patients without recorded contact.** The demographic extract carried a residential postcode but no general-practice registration, residence-start or residence-end field, so out-migration from NHS GGC could not be identified. Under a rule fixed before the corrected analyses were run, the primary population is therefore all registered cohort members, each contributing person-time from 2012 to death or the end of 2021, and the primary estimand is defined on registered closed-cohort person-time. Of the 102,934 patients, 20,000 (19·4%) had no recorded health-care contact of any kind in 2012–2021 (no hospital, emergency-department, investigation or dispensing record) and no recorded long-term condition; they contribute 199,746 patient-years (19·8%), all with zero carbon and no recorded conditions. If they were resident non-users of care, including them is correct; if they had left the area, their zero-carbon person-time inflates the contrast between people with and without conditions. Because “no recorded contact” is defined by the outcome itself, excluding these patients, or censoring each patient’s person-time 2 years after the last record, conditions on the outcome and cannot be a neutral primary analysis. The two analyses were therefore pre-specified as scenario sensitivity analyses under extreme assumptions about the cohort members with no recorded contact (excluding patients with no recorded contact in the decade; censoring person-time 2 years after a patient’s last record), to be reported in the main text if exclusion moved the 5+ *vs* 0 rate ratio by 10% or more. It moved it by 38·0% (10·72 to 6·65; censoring, 6·34; table S6), so both are reported in the main text. They are extreme scenarios for these 20,000 patients, not corrections, and they treat absence of records as departure, so they cannot identify out-migration (censoring also truncates the later person-time of patients who had contact).

All analyses were conducted inside the NHS GGC Safe Haven trusted research environment, and only aggregate, non-disclosive outputs left it. The study was approved by the NHS GGC Local Privacy Advisory Committee (IRAS 321198; REC 22/WS/1063). Data were de-identified before access and individual consent was not required.

#### S2. Data sources and linkage

Person-level linkage, through a pseudonymised Community Health Index-based key, of: Scottish Morbidity Records SMR01 (acute inpatient and day-case episodes), SMR04 (mental-health inpatient episodes) and SMR00 (out-patient attendances); unscheduled-care emergency department attendances (TrakCare); the Prescribing Information System record of community-pharmacy dispensing (coded to the British National Formulary, BNF, with dispensing and prescribing dates); laboratory and investigation contacts from SCI-Store; demographic data (age, sex, ethnicity and residential postcode); and National Records of Scotland death registrations (date and cause of death). Facility postcodes and residential postcodes give the travel origin–destination pairs (S4). Records were linked deterministically at person level on a pseudonymised Community Health Index (CHI)-based key within the NHS GGC Safe Haven; no probabilistic linkage was required. Per-record distances for SMR01 and SMR04 were linked to the year of the encounter through the record identifier of the raw extract. The study used the full population extract available to the project in the Safe Haven; study size was therefore fixed by the eligible population and no sample-size calculation was performed.

#### S3. Multimorbidity phenotyping

Long-term conditions were phenotyped from ICD-10 diagnosis codes (hospital and emergency-department records), BNF dispensing and the Charlson comorbidity flags of the comorbidity extract, using a predefined rule library (table S1; machine-readable definitions in the code package). The index has 77 condition labels; the count uses 63 conditions, because the 13 site-specific cancers are counted once as “any cancer” and myocardial infarction is counted within coronary artery disease. The rules are: - **Procedures never create a condition.** OPCS-4 procedure codes are used only to corroborate a condition already held from another route (table S1); no label is defined by procedures alone. - **Hospital diagnoses.** One record date suffices for most labels; conditions often coded at acute or uncertain presentations require two distinct record dates. At least one record must come from SMR01, SMR00 or SMR04 rather than from emergency-department (TrakCare) records alone, and SMR01 records are counted once per continuous inpatient stay. - **Dispensing routes.** Drug routes use condition-specific drugs (for example, insulin and oral antidiabetic drugs, levothyroxine, cholinesterase inhibitors), for which one dispensing suffices, or require repeated dispensing where the drugs have other uses, for example (full rules in table S1): hypertension, two dispensing dates of a first-line antihypertensive class (thiazide, ACE inhibitor, angiotensin-receptor blocker or dihydropyridine calcium-channel blocker) within 365 days, with no drug route when only an ACE inhibitor or receptor blocker is dispensed to someone with heart failure or myocardial infarction; depression and anxiety, dispensing in two consecutive calendar years (excluding duloxetine and low-dose tricyclics from the depression route); chronic pain, at least three months of opioid or neuropathic-pain dispensing in each of at least three years; epilepsy, arthropathy and Parkinson’s disease, dispensings more than 365 days apart; COPD or asthma, at least two dispensing dates in each of two years. - **Cancer.** A site code counts only when confirmed by an oncology or haematology attendance or a radiotherapy or chemotherapy procedure within −90 to +365 days; non-melanoma skin cancer (C44) is excluded. - **Evidence window and onset.** Evidence is restricted to records dated 2021 or earlier, and onset is the first date on which the rule is satisfied (for example, the second qualifying dispensing), not the date of the earliest contributing record. Two rules use later information: a site-specific cancer is dated at its site-code record although the confirming contact may follow by up to 365 days, and the hierarchy exclusions below apply over the whole 2012–2021 window; both can use information from after the start of a year, and their size was not estimated. - **De-duplication and overlaps.** Each label’s earliest qualifying date is kept, and pre-specified overlaps are resolved by hierarchy: the drug routes of arrhythmia, psychosis, anxiety and arthropathy do not count for patients who hold atrial fibrillation, dementia, alcohol misuse or inflammatory arthritis, respectively, at any time by 2021, so the exclusion applies in every year, including years before the excluding label’s onset (their diagnosis routes are unaffected).

The count uses a start-of-year cutoff: it includes only conditions with onset before 1 January of the index year, so a condition first established during a year counts from the following year. Multimorbidity was analysed as an ordered category (0, 1, 2, 3, 4 and 5 or more conditions; reference 0).

**Revision of the index.** These rules replace an earlier version of the index (72 labels, formed from a library of 92 by collapsing all cancer labels into one) in which procedure codes could create conditions (for example, colonoscopy creating inflammatory bowel disease and cataract surgery visual impairment), a single dispensing of drugs with other uses qualified (for example, one antihypertensive dispensing for hypertension, gabapentinoids for epilepsy), evidence was not restricted in time and de-duplication did not keep the earliest record. The revision changed the multimorbidity category of 30·0% of 2014–2021 patient-years (mean count 1·63 to 1·17; patient-years with no condition 44·4% to 50·6%, with five or more 10·9% to 5·4%). Under a rule fixed in advance (a change in at least 2% of patient-years), this is reported in the main text. With every other analysis step held equal (pharmacy trips dated by dispensing date, so the revised-index value is not the primary 10·72), the revision changed the 5+ *vs* 0 Tweedie rate ratio from 11·99 (11·77–12·22) to 10·37 (10·16–10·60) (table S4, panel E). The condition definitions have not been independently validated against clinical records; drug-defined routes partly reflect prescribing, and some misclassification of morbidity is likely.

#### S4. Distance estimation, visit categories and carbon calculation

The method extends the Olsen et al healthcare-travel carbon methodology to this cohort. - **S4.1 Distance.** Per-record one-way distances from the patient’s residential postcode to the attended facility postcode were supplied with the Safe Haven extract for out-patient (SMR00), acute inpatient and day-case (SMR01) and mental-health inpatient (SMR04) records, and linked to the year of each encounter through the record identifier. The analysis did not compute them, and the routing algorithm, road-network version and postcode-centroid precision were not documented in the materials available to the analysis; zero distances for defunct postcodes were treated as missing. For each patient-year, the distance for a visit category is the mean of that patient-year’s per-record distances: out-patient from SMR00, and admissions from SMR01 and SMR04 (a record-weighted mean). Investigations and emergency attendances have no recorded destination, so both use the patient’s same-year SMR01 distance as a proxy. Remaining gaps take the patient’s own mean distance across all years (SMR01, else

SMR00), and only if the patient has no distance record at all, the cohort median for the category. This carry-across replaced cohort-median imputation under a pre-specified rule (cohort-median imputation carrying at least 10% of any component’s distance). The source of each component’s distance is reported in table S7A (S4.10): out-patient and admission distances were the patient’s own recorded distance for 99·7–99·8% of patient-years with such contacts; investigation and emergency-department distances, which are proxies, came from the patient’s same-year admission record for 55–68% of patient-years with those contacts, from the patient’s records in other years for 29–41%, and from the cohort median for 3–5% (2·2–2·4% of their distance). No distance was validated against observed journeys. - **S4.2 Visit categories.** Out-patient (SMR00 attendances; consultation mode not recorded); investigations (S4.3); inpatient admission and day case (SMR01); emergency (emergency department attendances); and community pharmacy (dispensing days). Virtual and telephone contacts generate no travel, but they could not be distinguished in the out-patient records, so any recorded as attendances (particularly in 2020–2021) are counted as travel, overstating out-patient travel in those years. - **S4.3 Investigations.** Laboratory and phlebotomy investigation contacts. Laboratory contacts during an acute (SMR01) or psychiatric (SMR04) inpatient stay — sample date on or between admission and discharge — are excluded from travel-eligible investigations because they generate no separate journey. The laboratory extract contains no imaging records in any year (zero imaging dates per patient-year in every year 2012–2021; table S7B), so imaging travel is not captured; investigation travel is laboratory sampling only. Because imaging is absent in every year, the trend and the decomposition (S8) are not affected by changing imaging capture. - **S4.4 Return trips.** Distance is doubled (round trip) for all categories except emergency admissions, which are counted one way because the patient is admitted rather than returning home. An emergency-department attendance followed by admission is one journey: the attendance carries the outward leg and the admission only the journey home, so the admission is not given a second outward leg. - **S4.5 Same-day record-to-travel-day scaling (“chaining”).** When a patient attends several hospital services on one day, summing per-category distances over-counts travel. Hospital distance is therefore scaled by the chaining ratio: unique hospital travel days ÷ hospital records, capped at 1, where hospital records comprise out-patient, admission, day-case, emergency and travel-eligible investigation records, and travel days are the distinct dates of those records, including admission dates. Dispensing days are in neither the numerator nor the denominator. Because the ratio multiplies the summed per-record distances, hospital travel equals the number of hospital travel days × the record-weighted mean round-trip distance: each travel day is treated as one return trip of average length, not routed through the facilities attended that day. Community pharmacy is not chained, because it is a community rather than a hospital journey. In this paper “chained” labels the scaled outcome; a ratio below 1 shows more hospital records than travel dates, not demonstrated combining of separate appointments. The mean ratio fell from 0·98 with no conditions (7·0% of patient-years with a ratio below 1) to 0·88 with five or more (52·3%) (figure S3), and was 0·95–0·97 in every calendar year. The median ratio was 1 in every category up to four conditions and 0·93 with five or more; no patient-year in the released ratio distribution (509,568 patient-years with at least one counted hospital record) had a ratio below 0·05. Scaling reduced the cohort total from 10,664 to 9,846 t (7·7%), and the analysis without scaling gave a rate ratio of 11·11 (table S6). An alternative date-level chaining method, which assigns each travel day the distances of that day’s own records, was pre-specified as a sensitivity analysis but is not among the released outputs. - **S4.6 Zeros and community pharmacy.** Patient-years with no travel-generating contact are exact zeros. Community-pharmacy travel is modelled, not observed. Each unique dispensing date in a patient-year counts as one dedicated return trip, whatever the number of items dispensed that day, at a fixed 1·6 km each way (a nearest-pharmacy assumption; 3·2 km and 0·54 kg $CO_2e$ per trip at the reference factor), so patient-years with dispensing but no other contact are travel-positive. Some dispensing records carry a month-end placeholder date rather than the date of supply; because placeholder dates exceeded a pre-specified threshold (at least 10% of dispensings in an analysis year), trips are dated by the prescribing date for items dated to the month end and by the dispensing date otherwise (a hybrid date); dating every trip by its dispensing date is a sensitivity analysis (table S6). The linked data record neither the pharmacy used nor the distance travelled, nor whether medicines were collected in person, by a carer or proxy, together with other dispensings or another journey, or delivered; pharmacy trips are not chained with same-day hospital contacts, and dispensing to care-home residents is included in the primary outcome (excluded only in the S7 sensitivity analysis). The cohort mean pharmacy component (4·25 kg $CO_2e$ per patient-year) corresponds to about 7·9 dispensing days per patient-year, and the 14·57 kg with five or more conditions to about 27, frequencies at which some dispensings are likely to be delivered or collected together. The assumption may therefore substantially overstate dedicated patient travel; its influence is quantified in table S6 but cannot be resolved without journey-level data. - **S4.7 Carbon.** Carbon (kg $CO_2e$) = total annual distance (km) × 0·16844 kg $CO_2e$ per vehicle-km, the factor for an average car (diesel) in the UK Government 2021 greenhouse gas conversion factors [1], the source used by the Olsen et al method [2]. The reference factor is the UK Government 2021 passenger-vehicle factor for an average car (cars by size) with diesel fuel (0·16843 in the January 2022 revision of the workbook, an immaterial difference); it gives direct (tank-to-wheel) emissions. With the 2021 medium petrol-car factor (0·18785) every absolute value would be 11·5% higher, and with the average petrol-car factor (0·17431) 3·5% higher; every ratio and inequality index is unchanged. Well-to-tank fuel-supply emissions and vehicle manufacture are outside the boundary and were not added. Each contact is one vehicle round trip whatever the number of occupants: a carer travelling in the same car adds no emissions, and separate trips by carers or escorts, or the extra legs of a drop-off journey, are not counted. Scenario factors are not on one boundary: the local-bus (not London, 0·11774) and light-rail and tram (0·02861, as revised in January 2022) factors are per passenger-km and, like the reference car factor, exclude well-to-tank emissions, and the battery-electric car factor (average car, 0·05031) is from the UK electricity for EVs table, which counts electricity generation for charging, not tailpipe emissions, and excludes transmission and distribution losses. Scenario values are the reference distances rescaled by these factors; they supersede the electric-car and light-rail values in the released scenario output, which used earlier factors (about 0·0460 and 0·0289 kg $CO_2$e/km). Because the factor is a constant, every ratio estimated for distance is identical to the ratio for carbon. Alternative transport modes are represented by replacing the emission factor (S9). - **S4.8 Person-time.** In the intensity and Tweedie models, a log(person-time) offset (the fraction of the year alive) carries partial death-years; no patient-years are generated after death. - **S4.9 Transport-mode sensitivity by multimorbidity.** The outcome is modelled average-car-reference $CO_2$e: every contact is costed at 0·16844 kg $CO_2$e per vehicle-km because mode is not recorded for routine contacts. The only recorded mode is emergency-department arrival mode. Excluding emergency-specific modes (ambulance, air ambulance, police, virtual, unknown) and assigning private vehicle and out-of-hours transport the reference car factor, public transport the local-bus factor (0·11774 per passenger-km) and walking zero, the emergency-arrival factor fell from 0·1092 kg $CO_2$e/km with no conditions (63·0% private vehicle, 34·4% walking) to 0·1022 with five or more (58·4%, 38·4%), with 0·1078, 0·1060, 0·1036 and 0·1032 for one to four. Rescaling each category’s pooled 2012–2021 mean (4·03, 11·78, 16·41, 20·80, 24·77 and 32·78 kg $CO_2$e per patient-year on the average-car reference) by its factor ÷ 0·16844 gave 2·62, 7·54, 10·33, 12·80, 15·17 and 19·88, so the descriptive 5+ versus 0 mean ratio was 7·6 against 8·1 on the average-car reference. This is illustrative arithmetic on locked aggregates, without an uncertainty interval: emergency arrival mode is a proxy for routine-care travel, and the same factor is applied to every visit type within a category. - **S4.10 Additional checks: imaging capture and distance sources.** Additional sensitivity analyses were run on the same analysis dataset (with the primary-analysis switches); each script first reproduced the primary estimates exactly before reporting anything new. (i) Imaging: imaging dates per patient-year were 0·000, and patient-years with any imaging date 0·0%, in every year 2012–2021 (table S7B). Removing every imaging date as a separate trip therefore leaves every annual mean and the 2013 *vs* 2019 Kitagawa decomposition unchanged (composition +6·047, rate −3·872, total +2·175 kg $CO_2$e per patient-year; table S7C). (ii) Distance sources: patient-years with at least one trip in each component were classified by the source of that component’s distance (own record; the patient’s records in other years; cohort median), with shares of patient-years and of the component’s distance before same-day scaling (table S7A). For investigations and emergency attendances the own record is the patient’s same-year admission (SMR01) distance, a proxy by design. The cohort median carried at most 2·4% of any component’s distance.

#### S5. Statistical framework: two-part hurdle and Tweedie generalised linear models

**Outcome.** Annual healthcare-travel distance is semicontinuous: of 1,007,131 patient-years, 325,174 (32·3%) had zero travel distance and 681,957 (67·7%) had some travel (the released zero-inflation summary gives 325,175, a rounding difference of one patient-year); among patient-years with travel the mean was 85·7 km and the median 54 km (released zero-inflation summary), a right-skewed positive distribution. Distance was modelled on its continuous scale.

**S5.1 Two-part hurdle model (mechanism).** The outcome is modelled as a participation margin and an intensity margin, fitted separately. Participation (any travel *vs* none) is modelled with a modified-Poisson generalised linear model (Poisson family, log link, robust variance), giving a risk ratio for travelling at all. The participation model has no offset, so it compares annual probabilities of any travel; decedents’ partial final years (0·6% of patient-years) enter as observed, which slightly lowers their probability of travel. The risk ratio, not the odds ratio, is reported, because the participation odds ratio is non-collapsible and becomes very large when participation approaches saturation, as it does at higher multimorbidity. Intensity (distance among patient-years with travel) is modelled with a Gamma generalised linear model with log link and a log(person-time) offset, giving an intensity ratio. Because the two margins are separate conditional regressions, with their own covariate adjustment and, for intensity, a different sample, the product of their ratios is not in general an exact decomposition of the marginal rate ratio: for 5+ *vs* 0 conditions, $2·350 \times 4·604 = 10·82$, against the Tweedie estimate of 10·72. The participation and intensity ratios are therefore reported as separate model-based associations for each margin, not as exact component effects.

**S5.2 Tweedie model (headline).** A single marginal estimand is obtained from a Tweedie generalised linear model (compound Poisson–Gamma distribution, variance proportional to $\mu^p$), log link and log(person-time) offset, fitted to the full outcome including zeros, giving a marginal rate ratio. The power parameter $p$ ($1<p<2$)

was profiled on a subsample of 60,000 patient-years and then fixed (p=1·433 for the primary model and 1·396 for the prescription-volume-adjusted model). The Tweedie rate ratio is the headline estimate; the two-part models describe on which margin the association is larger.

**S5.3 Specification.** Linear predictor: multimorbidity category + age + sex + calendar year, with offset(log person-time) in the intensity and Tweedie models only. Multimorbidity is a treatment-coded factor (reference 0); age is continuous; sex is binary (reference male); calendar year is a factor.

**S5.4 Cluster-robust inference.** Each patient contributes up to ten correlated patient-years, so model-based confidence intervals are anticonservative. All estimates use cluster-robust (sandwich, HC0) standard errors clustered on patient.

**S5.5 E-values (exploratory).** For each headline rate ratio, an E-value (point estimate and confidence limit) was computed with the risk-ratio formula of VanderWeele and Ding, treating the Tweedie ratio of mean annual carbon as if it were a risk ratio; the confidence-limit E-value uses the limit nearer the null (1 if the interval crosses the null). The E-value was derived for risk ratios of binary outcomes; its transfer to a conditional ratio of means of a semicontinuous outcome has not been validated here, so the values are reported as a heuristic indication of the scale of confounding needed, not as formal evidence of robustness. E-values also address only unmeasured confounding of the exposure–outcome association: they do not cover measurement error in the modelled travel proxy (including the pharmacy-trip assumption), misclassification of conditions or exposure, selection (including the patients without recorded contact, S1), or the mediation structure discussed in S6.

**S5.6 Calibration.** Observed mean carbon was compared with the mean fitted by the primary Tweedie model, overall, by multimorbidity category and by decile of fitted value (table S4, panel D). The observed/fitted ratio was 0·996 overall, 0·994–1·003 across multimorbidity categories and 0·968–1·066 across fitted deciles.

#### S6. Prescription volume: primary and prescription-volume-conditioned models

Higher recorded multimorbidity was accompanied by more prescribing and dispensing, which contribute to the modelled travel outcome. Annual prescription volume is therefore plausibly on the pathway between multimorbidity and travel carbon, a potential mediator rather than a confounder, although, because it is measured in the same year as the outcome, it may also partly reflect the same episodes of care that generate travel. Two models were fitted with the S5 specification. - **Primary model (total association).** Multimorbidity + age + sex + calendar year; prescription volume omitted. This estimates the total association of multimorbidity with travel carbon, including the part that runs through prescribing, and is the source of the headline estimate (5+ *vs* 0 Tweedie rate ratio 10·72, 95% CI 10·50–10·95). - **Prescription-volume-conditioned model (secondary).** Additionally adjusts for annual prescription volume: the number of distinct therapeutic products (approved product names) dispensed to the patient in the year, excluding non-therapeutic BNF items, in five categories (0 [reference; including years with no dispensing], 1, 2, 3–4, 5 or more). It counts different products, not dispensing days or pharmacy trips. The multimorbidity coefficient is then the association with travel carbon among patient-years with similar prescription volume (5+ *vs* 0 Tweedie rate ratio 2·85, 2·78–2·93; table S4). Because the adjustment is for a contemporaneous potential mediator in observational data, this is not a causal direct effect: conditioning on a mediator can introduce bias when the mediator and the outcome share unmeasured causes, and it does not give a mathematical bound on the direct effect.

The total association is primary because the policy question is the carbon burden of managing multimorbidity, which necessarily includes the prescribing, dispensing and monitoring that the condition burden generates — precisely the pathways that service redesign targets. The prescription-volume-conditioned estimate is therefore reported as a conditional association, not as a corrected estimate or a bound. A log-link rate ratio is collapsible when an added covariate is independent of the exposure, so the change between the two models is not a general scale artefact; it reflects the strong association of prescription volume with both multimorbidity and travel, through mediation and possibly through mediator–outcome confounding. The change is therefore described as an attenuation consistent with a prescribing-related pathway, not as a formal mediated proportion. The attenuation is consistent with a substantial share of the gradient accompanying prescribing-related travel (dispensing and drug monitoring), which the visit-type composition (main figure 3) also places in the community-pharmacy and investigations categories; the two are not independent, because prescription volume and modelled pharmacy travel both derive from dispensing records.

#### S7. Sensitivity analyses

The 5+ *vs* 0 contrast was re-estimated, with all three components, under the following specifications (results in table S6): - **Pharmacy:** community-pharmacy distance of 1·0 km and 2·5 km each way; 30% of pharmacy dispensing assumed home-delivered, implemented as a uniform 30% reduction in every patient-year’s pharmacy distance rather than removal of individual dispensing days (so participation is unchanged); pharmacy trips capped at 12 and at 6 per year; care-home pharmacy dispensing excluded; every pharmacy trip dated by its dispensing date (the as-recorded date, without the month-end correction of S4.6); and pharmacy excluded altogether, with the model fitted to non-pharmacy carbon. - **Hospital contacts:** inpatient-stay laboratory contacts added back (an approximate add-back reversing the exclusion in S4.3); no record-to-travel-day scaling (unscaled hospital distance); and investigation dates without another hospital contact on the same day costed at a community phlebotomy distance of 1, 2 or 5 km each way instead of the hospital-distance proxy. - **Person-time:** decedents’ death-years excluded; 2020–2021 excluded (COVID-19 period); the entry year (2012) and a two-year accrual period (2012–2013) excluded (baseline data accrual; S10); and the always-alive subcohort (97,200 patients who survived to the end of follow-up; 972,000 patient-years), a survivorship check. - **Patients without recorded contact (S1):** the 20,000 patients with no recorded contact excluded (807,385 patient-years); and each patient’s person-time censored 2 years after the last record (790,350 patient-years). These are scenario sensitivity analyses under extreme assumptions about the cohort members with no recorded contact; both condition on the outcome, are not corrections and treat absence of records as departure, so they cannot identify out-migration (censoring also truncates the later person-time of patients who had contact).

#### S8. Kitagawa temporal decomposition (exploratory, descriptive)

The change in mean annual carbon between two years was decomposed by the Kitagawa method into a composition effect — the contribution of the shifting distribution of the number of recorded conditions as the fixed cohort ages — and a rate effect — the contribution of changing carbon within multimorbidity categories — which sum exactly to the observed change. The components are accounting quantities, not causal shares. The rate effect is presented as a single term; it is not split further into visit-frequency and distance-per-visit terms, because such a split of a ratio of means is not exact. The primary comparison is 2013 *vs* 2019, which avoids the entry year (2012, affected by baseline data accrual) and the COVID-19 period. Because imaging is absent in every year (S4.3, S4.10), the trend and the decomposition are not affected by changing imaging capture: with every imaging date removed as a separate trip the 2013 *vs* 2019 decomposition is unchanged (table S7C). The 2016–2021 comparison showed the same pattern. Results (kg $CO_2$e per patient-year):

| Comparison | Mean in first year | Mean in second year | Observed change | Composition effect | Rate effect |
| --- | ---: | ---: | ---: | ---: | ---: |
| 2013 *vs* 2019 (primary; main figure 4B) | 8·88 | 11·05 | +2·18 | +6·05 | −3·87 |
| 2016 *vs* 2021 | 9·75 | 11·13 | +1·38 | +2·56 | −1·19 |
| 2013 *vs* 2019, always-alive subcohort | 8·13 | 10·55 | +2·42 | +5·89 | −3·47 |

The components are descriptive point decompositions with no uncertainty interval. The rate effect is not interpreted as an established efficiency change, because cumulative ascertainment of conditions over follow-up changes the clinical make-up of each multimorbidity category over time and can by itself produce a declining within-category rate (S10).

#### S9. Illustrative population scenarios and transport scenarios

The cohort mean carbon per patient-year over all 1,007,131 patient-years (9·78 kg $CO_2$e, average-car reference) was scaled to National Records of Scotland mid-2022 populations: aged 50 years or older (NHS GGC 439,141; Scotland 2,222,850) and aged 50–64 years (NHS GGC 241,232; Scotland 1,170,412). The population year (mid-2022) postdates the 2012–2021 cohort rates it is combined with, a further reason the figures are illustrative. These are illustrative scenarios, not estimates: the rate of a single-board cohort born 1956–1960 is applied to all residents aged 50 years or older, an extrapolation that has not been validated, and the dominant uncertainties — the emission factor, the road-distance travel proxy, the transport mode of different age groups, the representativeness of the cohort and the treatment of patients without recorded contact (S1) — are not quantified, so no interval is attached. A patient-clustered bootstrap gave sampling intervals of about ±0·3%, which are not reported because they would imply a precision the scenarios do not have. Each scenario replaces the reference emission factor; relative to the reference car, mean carbon was 29·9% for electric car, 69·9% for local bus, 17·0% for light rail and 63·5% for the emergency-arrival mode mix, an illustrative scenario that applies recorded emergency-department arrival modes (after excluding emergency-specific modes, 32·4% of arrivals) to all travel, not an observed saving or a bound, and that weights modes by attendances rather than distance, so if walked journeys are shorter the reduction is overstated (alternative plausible mixes of the same arrival counts give 55–88% of the reference); it is derived from arrivals in 2012–2022, an ancillary sample extending beyond the 2012–2021 analysis window (implied factors 0·0503, 0·1177, 0·0286 and 0·1069 kg $CO_2$e/km; 0·1065 with 2012–2021 arrivals only). The scenarios assume that the cohort’s rate applies across the corresponding population; they are not observed national totals (table S5).

#### S10. Data quality and design features

The closed-cohort design removes in-migration selection; person-time offsets handle mortality attrition and partial years; cluster-robust standard errors handle within-patient correlation; and the start-of-year condition cutoff avoids counting the index event. Residents who moved out of NHS GGC during follow-up could not be identified (S1): their subsequent person-time remained in the cohort, but care received outside the health board was not captured, which would understate travel carbon for that person-time, and their later years record no new conditions and can appear as zero-travel years, which would tend to bias the 5+ *vs* 0 contrast away from the null (such years accrue in the low-multimorbidity categories), by an amount the data cannot quantify. The 20,000 patients with no recorded contact in the whole decade are the clearest such case; excluding them or censoring at the last record gives extreme-scenario sensitivity analyses for them, which condition on the outcome and treat absence of records as departure, so they cannot identify out-migration (censoring also truncates the later person-time of patients who had contact) (S1, S7). Recorded conditions in the entry year (2012) are under-ascertained relative to later years, because conditions are ascertained cumulatively from records accrued over follow-up (mean recorded count 0·12 in 2012 and 1·55 in 2021; table S2), whereas health-care activity was already substantial at entry (mean 3·88 dispensed drugs and 65·6% of patient-years with any travel in 2012; table S3). Many patients with established disease are therefore classed in low multimorbidity categories in the early years: in 2012, patient-years with no recorded condition averaged 3·20 dispensed drugs and 7·07 kg $CO_2e$, against 1·33 and 3·26 kg $CO_2e$ in 2016, and only 35 patients had five or more recorded conditions (table S3). Such misclassification would tend to attenuate contrasts, but the direction of the net bias is not established: the early-year categories also differ in composition and size, ascertainment continues to accrue after 2013, and excluding early years changes the calendar period as well as ascertainment. Excluding 2012 and 2012–2013 increased the 5+ *vs* 0 Tweedie rate ratio from 10·72 to 10·80 and 10·95 (table S6), which is compatible with attenuation but cannot by itself establish its direction or size. The post-accrual estimate (2012–2013 excluded; 10·95, 95% CI 10·72–11·19; 801,684 patient-years) is therefore reported alongside the full-period headline as the estimate least affected by baseline data accrual; the full-period estimate remains the headline because it uses all follow-up and carries the full set of contrasts and E-values.

---

### Supplementary Tables

#### Table S1. Phenotype rules for every condition label in the multimorbidity index

| Condition label | Group | Counted in the index as | Hospital-diagnosis route (ICD-10; qualifying records) | Dispensing route (rule: BNF codes or drugs) | Charlson flag route | OPCS-4 corroboration only (never creates a label) | Change from earlier index |
|---|---|---|---|---|---|---|---|
| Alcohol misuse | Addiction | Itself | E52, F10, G621, I426, K292, K700, K703, K709, T51, Z502, Z714, Z721; 2 record dates (≥1 non-TRAK) | 1 dispensing (condition-specific drugs): 0410010B0, 0410010A0, 0410010D0 | — | — | changed |
| Anaemia | Blood | Itself | D55-D58, D60, D61; 1 record date (≥1 non-TRAK) | — | — | — | kept |
| Anxiety | MentalHealth | Itself | F40-F48; 1 record date (≥1 non-TRAK); excluding F454; not if Alcohol misuse held | dispensing in 2 consecutive calendar years: 0401020 | — | — | changed |
| Any cancer | Cancer | Itself | union of the 13 site cancers (and Charlson malignancy) | — | — | — | derived |
| Aortic aneurysm | CV | Itself | I71; 1 record date (≥1 non-TRAK) | — | — | L18, L19, L27, L28 | rebuilt |
| Arrhythmia | CV | Itself | I44-I49 except I48; 1 record date (≥1 non-TRAK); not if Atrial fibrillation held | 1 dispensing (condition-specific drugs): 0203020D0, 0203020F0, 0203020G0, 0203020X0, 0203020I0, 0203020P0, 0203020S0, 0203020R0, 0203020U0 | — | K60, K61, K572, K574, K576, K578, K579 | changed |
| Arthropathy | MSK | Itself | M00-M25 except M05, M06, M08; 1 record date (≥1 non-TRAK); not if Inflammatory arthritis and connective tissue disease held | dispensings more than 365 days apart: 1001030 | — | W37, W38, W39, W40, W41, W42, W93, W94, W95 | changed |
| Atrial fibrillation | CV | Itself | I48; 1 record date (≥1 non-TRAK) | ≥3 months with both drug classes: 0203020I0, 0203020D0, 0201010F0, 0203020X0; 0208020H0, 0208020Z0, 0208020X0, 0208020AA, 020802000, 0208020N0, 0208020Y0, 0208020V0 | — | K571, K575, K62 | changed |
| Bone cancer | Cancer | Any cancer | C40-C41; site code confirmed by an oncology or haematology out-patient attendance or a radiotherapy or chemotherapy code (OPCS-4 X65, X67, X70–X73) within −90 to +365 days | — | — | — | changed |
| Breast cancer | Cancer | Any cancer | C50; site code confirmed by an oncology or haematology out-patient attendance or a radiotherapy or chemotherapy code (OPCS-4 X65, X67, X70–X73) within −90 to +365 days | — | — | B27, B28 | changed |
| Bullous disease | Skin | Itself | L10-L14; 1 record date (≥1 non-TRAK) | — | — | — | kept |
| Cardiomyopathy | CV | Itself | I42, I43; 1 record date (≥1 non-TRAK) | — | — | — | kept |
| Chronic heart failure | CV | Itself | I50; 1 record date (≥1 non-TRAK) | — | Yes | K02 | kept |
| Chronic kidney disease | KUB | Itself | N18-N19, Z49, Z992, Z940; 1 record date (≥1 non-TRAK) | — | Yes | X40, X41, M01, M026, M027 | renamed |

| Condition label | Group | Counted in the index as | Hospital-diagnosis route (ICD-10; qualifying records) | Dispensing route (rule: BNF codes or drugs) | Charlson flag route | OPCS-4 corroboration only (never creates a label) | Change from earlier index |
|---|---|---|---|---|---|---|---|
| Chronic Liver | Liver.GB.Panc | Itself | K70-K77; 1 record date (≥1 non-TRAK) | — | Yes | — | kept |
| Chronic pain | Neurology | Itself | F454, M432-M436, M508, M509, M51, M531-M533, M538, M539, M54, M608, M609, M633, M790-M792, M796, M797, M961; 1 record date (≥1 non-TRAK) | ≥3 months with dispensing in each of ≥3 years: 0407020; 0407030; 0408010; 0407010 | — | — | changed |
| Chronic viral hepatitis B | Infection | Itself | B180-B181; 1 record date (≥1 non-TRAK) | — | — | — | changed |
| Chronic viral hepatitis C | Infection | Itself | B182; 1 record date (≥1 non-TRAK) | — | — | — | kept |
| CNS cancer | Cancer | Any cancer | C69-C72; site code confirmed by an oncology or haematology out-patient attendance or a radiotherapy or chemotherapy code (OPCS-4 X65, X67, X70–X73) within −90 to +365 days | — | — | — | changed |
| Coagulation disorders | Blood | Itself | D65-D69; 2 separate SMR01 admissions | — | — | — | kept |
| Congenital heart diseases | CV | Itself | Q20-Q28; 1 record date (≥1 non-TRAK) | — | — | K04 | kept |
| COPD/asthma | Respiratory | Itself | J41-J47; 1 record date (≥1 non-TRAK) | ≥2 dispensing dates in each of 2 years: 0301011, 0301012, 030102, 030200, 030301 | Yes | — | changed |
| Coronary artery disease | CV | Itself | I20, I24, I25; 1 record date (≥1 non-TRAK) | — | — | K40, K41, K42, K43, K44, K45, K46, K49, K50, K75 | kept |
| Dementia | MentalHealth | Itself | F00-F03, F051, G30, G31; 1 record date (≥1 non-TRAK) | 1 dispensing (condition-specific drugs): 0411000E0, 0411000R0, 0411000G0, 0411000M0 | Yes | — | changed |
| Depression | MentalHealth | Itself | F313-F315, F32, F33, F341; 1 record date (≥1 non-TRAK) | dispensing in 2 consecutive calendar years (no duloxetine; no low-dose tricyclic): 04030 | — | — | changed |
| Dermatitis | Skin | Itself | L20-L30; 1 record date (≥1 non-TRAK) | — | — | — | kept |
| Developmental | MentalHealth | Itself | F80-F89; 1 record date (≥1 non-TRAK) | — | — | — | kept |
| Diabetes | Endocrine | Itself | E10-E14; 1 record date (≥1 non-TRAK) | 1 dispensing (condition-specific drugs): 0601011, 0601012, 0601020, 0601021, 0601022, 0601023 | Yes | — | changed |
| Epilepsy | Neurology | Itself | G40-G41; 1 record date (≥1 non-TRAK) | dispensings more than 365 days apart: 0408010 | — | — | changed |
| External agents | Respiratory | Itself | J60-J67; 1 record date (≥1 non-TRAK) | — | — | — | changed |
| Female genital cancer | Cancer | Any cancer | C51-C58; site code confirmed by an oncology or haematology out-patient attendance or a radiotherapy or chemotherapy code (OPCS-4 X65, X67, X70–X73) within −90 to +365 days | — | — | — | changed |
| Female pelvic diseases | Pelvic | Itself | N70-N98; 2 record dates (≥1 non-TRAK) | — | — | — | changed |
| GB diseases | Liver.GB.Panc | Itself | K80-K83; 2 record dates (≥1 non-TRAK) | — | — | — | changed |
| GIT cancer | Cancer | Any cancer | C15-C26; site code confirmed by an oncology or haematology out-patient attendance or a radiotherapy or chemotherapy code (OPCS-4 X65, X67, X70–X73) within −90 to +365 days | — | — | H04, H05, H06, H07, H08, H09, H10, H11, H29, H33 | changed |
| Glomerular/Tubular | KUB | Itself | N00-N16; 1 record date (≥1 non-TRAK) | — | — | — | kept |

| Condition label | Group | Counted in the index as | Hospital-diagnosis route (ICD-10; qualifying records) | Dispensing route (rule: BNF codes or drugs) | Charlson flag route | OPCS-4 corroboration only (never creates a label) | Change from earlier index |
| --- | --- | --- | --- | --- | --- | --- | --- |
| Haematological cancer | Cancer | Any cancer | C81-C96; site code confirmed by an oncology or haematology out-patient attendance or a radiotherapy or chemotherapy code (OPCS-4 X65, X67, X70–X73) within −90 to +365 days | — | — | — | changed |
| Hearing loss | ENT | Itself | H90-H91; 1 record date (≥1 non-TRAK) | — | — | — | rebuilt |
| HIV | Infection | Itself | B20-B24, Z21; 1 record date (≥1 non-TRAK) | — | Yes | — | changed |
| Hypertension | CV | Itself | I10-I13, I15; 1 record date (≥1 non-TRAK) | 2 first-line dispensing dates ≤365 days apart (not ACEi/ARB alone with heart failure or MI): 0202010; thiazide by name in chapter 02 (combinations); 0205051; 0205052; dihydropyridine by name in chapter 02 (0206020 and combinations) | — | — | changed |
| Hypothyroidism | Endocrine | Itself | E00-E03, E890; 1 record date (≥1 non-TRAK) | 1 dispensing (condition-specific drugs): 0602010V0, 0602010Z0, 0602010M0 | — | — | kept |
| Infiltrative diseases | Respiratory | Itself | J82, J84; 1 record date (≥1 non-TRAK) | — | — | — | kept |
| Inflammatory arthritis and connective tissue disease | MSK | Itself | M05, M06, M08, M315, M32-M34, M351, M353, M360; 1 record date (≥1 non-TRAK) | ≥2 months with both drug classes: 1001030C0, 1001030U0, 1001030L0, 0105010E0; 1001010 | Yes | — | renamed |
| Inflammatory bowel disease | GI | Itself | K50, K51; 1 record date (≥1 non-TRAK) | dispensings more than 90 days apart: 0105010 | — | — | changed |
| Inflammatory CNS | Neurology | Itself | G00-G09; 2 record dates (≥1 non-TRAK) | — | — | — | changed |
| Intellectual disabilities | MentalHealth | Itself | F70-F79; 1 record date (≥1 non-TRAK) | — | — | — | kept |
| Irritable bowel syndrome | GI | Itself | K58; 1 record date (≥1 non-TRAK); excluding C18-C21,C25,C56,C785,C796,D017,D019,D371-D375,K50-K51,K702-K703,K740,K742,K746,K860-K861,K90,K912 | — | — | — | kept |
| Male genital cancer | Cancer | Any cancer | C60-C63; site code confirmed by an oncology or haematology out-patient attendance or a radiotherapy or chemotherapy code (OPCS-4 X65, X67, X70–X73) within −90 to +365 days | — | — | M61 | changed |
| Male genital disease | Pelvic | Itself | N43-N53; 1 record date (≥1 non-TRAK) | — | — | — | kept |
| Mesothelial cancer | Cancer | Any cancer | C45-C49; site code confirmed by an oncology or haematology out-patient attendance or a radiotherapy or chemotherapy code (OPCS-4 X65, X67, X70–X73) within −90 to +365 days | — | — | — | changed |
| Multiple sclerosis | Neurology | Itself | G35, G36, G37, H46; 2 separate SMR01 admissions | — | — | — | kept |
| Muscle disease | Neurology | Itself | G70-G73; 1 record date (≥1 non-TRAK) | — | — | — | kept |
| Myocardial infarction | CV | Coronary artery disease | I21-I22; 1 record date (≥1 non-TRAK) | — | Yes | — | kept |
| Neuropathy | Neurology | Itself | G50-G65; 2 record dates (≥1 non-TRAK) | — | — | — | changed |
| Obesity | Endocrine | Itself | E65-E68; 1 record date (≥1 non-TRAK) | — | — | G30, G32, G284, G285 | kept |

| Condition label | Group | Counted in the index as | Hospital-diagnosis route (ICD-10; qualifying records) | Dispensing route (rule: BNF codes or drugs) | Charlson flag route | OPCS-4 corroboration only (never creates a label) | Change from earlier index |
|---|---|---|---|---|---|---|---|
| Osteoporosis | MSK | Itself | M80-M85; 1 record date (≥1 non-TRAK) | 1 dispensing (condition-specific drugs): 0606020A0, 0606020C0, 0606020W0, 0606020P0, 0606020R0, 0606020T0, 0606020X0, 0606020U0, 0606020V0 | — | — | kept |
| Other degenerative diseases | Neurology | Itself | G10-G32 except G20-G22, G30-G31; 1 record date (≥1 non-TRAK) | — | — | — | changed |
| Pancreas | Liver.GB.Panc | Itself | K86; 1 record date (≥1 non-TRAK) | — | — | — | changed |
| Papulosquamous disease | Skin | Itself | L41-L45; 1 record date (≥1 non-TRAK) | — | — | — | kept |
| Paralytic/palsy | Neurology | Itself | G80-G83; 1 record date (≥1 non-TRAK) | — | Yes | — | kept |
| Parkinson’s disease | Neurology | Itself | G20; 1 record date (≥1 non-TRAK) | dispensings more than 365 days apart: 0409010 | — | — | changed |
| Peptic ulcer disease | GI | Itself | K25-K28; 1 record date (≥1 non-TRAK) | — | Yes | — | changed |
| Peripheral vascular disease | CV | Itself | I702, I73; 1 record date (≥1 non-TRAK) | — | Yes | L59, L541, L544, L631, L635, L16, L20, L21, L22 | kept |
| Personality disorders | MentalHealth | Itself | F60-F61; 1 record date (≥1 non-TRAK) | — | — | — | changed |
| Pleural disease | Respiratory | Itself | J90-J94; 2 record dates (≥1 non-TRAK) | — | — | — | changed |
| Prostate disease | KUB | Itself | N40-N42; 1 record date (≥1 non-TRAK) | — | — | M65 | kept |
| Psoriasis | Skin | Itself | L400-L404, L408, L409; 1 record date (≥1 non-TRAK) | 1 dispensing (condition-specific drugs): 1305020 | — | — | changed |
| Respiratory cancer | Cancer | Any cancer | C30-C39; site code confirmed by an oncology or haematology out-patient attendance or a radiotherapy or chemotherapy code (OPCS-4 X65, X67, X70–X73) within −90 to +365 days | — | — | E54 | changed |
| Schizophrenia/Psychosis | MentalHealth | Itself | F20-F29; 1 record date (≥1 non-TRAK); not if Dementia held | depot or clozapine, or repeated oral antipsychotic: 0402020; 0402010; 0402010 | — | — | changed |
| Severe constipation | GI | Itself | K558, K560, K564, K567, K590, K631, K634; SMR01 admissions in 2 consecutive years; excluding C17-C21,C451,C48,C51-C58,C60-C68,C785-C786,D017,D019,D371-D375,K50-K51,K660,N736,N994 | — | — | — | changed |
| Skin cancer | Cancer | Any cancer | C43; site code confirmed by an oncology or haematology out-patient attendance or a radiotherapy or chemotherapy code (OPCS-4 X65, X67, X70–X73) within −90 to +365 days | — | — | — | changed |
| Spondylopathies/Dorsopathies | MSK | Itself | M45-M49; 1 record date (≥1 non-TRAK) | — | — | V25, V26, V27, V28, V29, V33, V34, V37, V38 | kept |
| Stroke or TIA | CV | Itself | G450-G453, G458-G459, I60, I61, I63, I64, I69; 1 record date (≥1 non-TRAK) | — | Yes | — | changed |
| Thromboembolism | CV | Itself | I26, I801-I803, I81-I82; SMR01 VTE admission followed by oral anticoagulant within 90 days | — | — | — | changed |
| Thyroid/Endocrine cancer | Cancer | Any cancer | C73-C75; site code confirmed by an oncology or haematology out-patient attendance or a radiotherapy or chemotherapy code (OPCS-4 X65, X67, X70–X73) within −90 to +365 days | — | — | — | changed |

| Condition label | Group | Counted in the index as | Hospital-diagnosis route (ICD-10; qualifying records) | Dispensing route (rule: BNF codes or drugs) | Charlson flag route | OPCS-4 corroboration only (never creates a label) | Change from earlier index |
| --- | --- | --- | --- | --- | --- | --- | --- |
| Upper airway cancer | Cancer | Any cancer | C00-C14; site code confirmed by an oncology or haematology out-patient attendance or a radiotherapy or chemotherapy code (OPCS-4 X65, X67, X70–X73) within −90 to +365 days | — | — | — | changed |
| Urinary tract cancer | Cancer | Any cancer | C64-C68; site code confirmed by an oncology or haematology out-patient attendance or a radiotherapy or chemotherapy code (OPCS-4 X65, X67, X70–X73) within −90 to +365 days | — | — | M34 | changed |
| Valvular heart disease | CV | Itself | I05-I08, I34-I37; 1 record date (≥1 non-TRAK) | — | — | K25, K26, K27, K28 | changed |

ICD-10 codes are matched as prefixes, with ranges expanded; “record dates” count distinct dates, with SMR01 counted once per continuous inpatient stay, and at least one qualifying record must come from SMR01, SMR00 or SMR04 rather than from emergency-department (TrakCare) records alone (“≥1 non-TRAK” in the table). A label is held from the earliest date on which any of its routes (hospital diagnosis, dispensing or Charlson flag) is satisfied, using evidence dated 2021 or earlier; dispensing-route onset is the date on which the dispensing rule is first met. OPCS-4 codes in the corroboration column never create or date a label. Counted in the index as: the 13 site cancers are counted once as “any cancer”, and myocardial infarction within coronary artery disease, giving 63 counted conditions. “Change from earlier index” records how each label relates to the 92 labels of the earlier phenotype library, from which the earlier index’s 72 labels were formed (kept, changed, renamed, rebuilt or derived; 15 earlier labels defined only by procedures or no longer used were dropped). Machine-readable definitions are in the code package (see Code availability). BNF=British National Formulary. VTE=venous thromboembolism.

#### Table S2. Cohort attrition and annual summaries, 2012–2021

| Year | Patients alive at start of year | Deaths in year | Cumulative deaths | Retention at start of year (% of 2012) | Mean number of long-term conditions | Mean travel distance (km per PY) | Mean travel carbon (kg $CO_2e$ per PY) |
| --- | ---: | ---: | ---: | ---: | ---: | ---: | ---: |
| 2012 | 102,934 | 421 | 421 | 100·0 | 0·12 | 51·0 | 8·59 |
| 2013 | 102,513 | 456 | 877 | 99·6 | 0·42 | 52·7 | 8·88 |
| 2014 | 102,057 | 479 | 1,356 | 99·1 | 0·72 | 53·4 | 9·00 |
| 2015 | 101,578 | 487 | 1,843 | 98·7 | 0·91 | 54·7 | 9·21 |
| 2016 | 101,091 | 504 | 2,347 | 98·2 | 1·03 | 57·9 | 9·75 |
| 2017 | 100,587 | 539 | 2,886 | 97·7 | 1·14 | 59·6 | 10·05 |
| 2018 | 100,048 | 582 | 3,468 | 97·2 | 1·25 | 62·9 | 10·60 |
| 2019 | 99,466 | 643 | 4,111 | 96·6 | 1·35 | 65·6 | 11·05 |
| 2020 | 98,823 | 789 | 4,900 | 96·0 | 1·46 | 57·1 | 9·63 |
| 2021 | 98,034 | 834 | 5,734 | 95·2 | 1·55 | 66·1 | 11·13 |

Closed cohort (no in-migration): person-time ends only at death, and out-migration was not recorded (Supplementary Methods S1). Each patient alive at the start of a year contributes one patient-year (partial years for decedents are weighted by the person-time offset in models). Total 1,007,131 patient-years. The study window was defined to 31 January 2022, but all analyses use complete calendar years 2012–2021: contacts, deaths and person-time after 31 December 2021, including January 2022, are not included, which is why no table has a 2022 row and why the yearly patient-years sum to 1,007,131. The 2012 values are affected by baseline data accrual. PY=patient-year.

### Table S3. Cohort characteristics by multimorbidity category and snapshot year, whole-cohort characteristics, and ethnicity completeness

#### (A) Characteristics by number of long-term conditions and snapshot year

| Snapshot | Number of long-term conditions | Patient-years | Mean age (years) | Female (%) | Mean dispensed drugs | Travel distance, mean (SD), km per PY | Travel distance, median, km per PY | Travel carbon, mean (SD), kg $CO_2e$ per PY | Mean travel-generating visits |
| --- | --- | --- | --- | --- | --- | --- | --- | --- | --- |
| 2012 (baseline) | 0 | 93,789 | 53·9 | 49·4 | 3·20 | 42·0 (75·6) | 16·0 | 7·07 (12·74) | 7·7 |
| 2012 (baseline) | 1 | 6,987 | 54·0 | 48·1 | 9·76 | 128·0 (144·2) | 91·0 | 21·56 (24·29) | 24·3 |
| 2012 (baseline) | 2 | 1,604 | 54·1 | 43·8 | 13·69 | 179·4 (180·3) | 126·0 | 30·22 (30·36) | 34·7 |
| 2012 (baseline) | 3 | 432 | 54·2 | 36·8 | 15·46 | 224·2 (256·9) | 145·3 | 37·76 (43·28) | 43·4 |
| 2012 (baseline) | 4 | 87 | 54·4 | 35·6 | 18·00 | 298·0 (411·9) | 177·3 | 50·20 (69·39) | 49·2 |
| 2012 (baseline) | 5+ | 35 | 54·1 | 51·4 | 22·09 | 297·4 (338·7) | 191·1 | 50·09 (57·06) | 68·9 |
| 2016 | 0 | 54,147 | 57·9 | 46·4 | 1·33 | 19·3 (47·4) | 0·0 | 3·26 (7·98) | 3·1 |
| 2016 | 1 | 20,459 | 57·9 | 50·5 | 4·86 | 66·7 (84·1) | 45·5 | 11·24 (14·16) | 12·3 |
| 2016 | 2 | 11,949 | 58·0 | 52·9 | 7·59 | 96·7 (107·0) | 70·8 | 16·28 (18·02) | 18·3 |
| 2016 | 3 | 6,689 | 58·0 | 55·0 | 10·28 | 127·9 (122·9) | 98·0 | 21·55 (20·71) | 24·5 |
| 2016 | 4 | 3,770 | 58·1 | 56·7 | 12·74 | 155·7 (153·8) | 119·5 | 26·22 (25·90) | 30·4 |
| 2016 | 5+ | 4,077 | 58·1 | 55·8 | 16·48 | 207·0 (174·1) | 160·9 | 34·87 (29·32) | 41·7 |
| 2019 | 0 | 46,086 | 60·9 | 46·3 | 1·14 | 18·8 (55·1) | 0·0 | 3·17 (9·29) | 2·9 |
| 2019 | 1 | 19,860 | 60·9 | 49·8 | 4·38 | 65·5 (83·6) | 43·8 | 11·03 (14·08) | 11·7 |
| 2019 | 2 | 13,319 | 60·9 | 51·5 | 6·83 | 93·8 (104·7) | 66·6 | 15·81 (17·63) | 17·4 |
| 2019 | 3 | 8,080 | 61·0 | 54·3 | 9·15 | 121·6 (124·4) | 91·8 | 20·48 (20·95) | 23·0 |
| 2019 | 4 | 5,120 | 61·0 | 54·4 | 11·39 | 145·2 (133·3) | 113·4 | 24·45 (22·46) | 28·2 |
| 2019 | 5+ | 7,001 | 61·1 | 56·0 | 15·30 | 197·5 (170·2) | 156·3 | 33·27 (28·67) | 39·0 |
| 2021 | 0 | 41,929 | 62·9 | 46·5 | 0·96 | 16·4 (49·0) | 0·0 | 2·76 (8·25) | 2·6 |
| 2021 | 1 | 19,167 | 62·9 | 49·2 | 3·93 | 60·4 (86·1) | 38·4 | 10·17 (14·49) | 11·0 |
| 2021 | 2 | 13,622 | 62·9 | 50·9 | 6·19 | 89·3 (121·6) | 60·8 | 15·04 (20·49) | 16·4 |
| 2021 | 3 | 8,723 | 63·0 | 53·7 | 8·32 | 113·1 (116·8) | 83·2 | 19·05 (19·67) | 21·6 |
| 2021 | 4 | 5,783 | 63·0 | 54·4 | 10·40 | 135·7 (131·3) | 103·2 | 22·86 (22·12) | 26·7 |
| 2021 | 5+ | 8,810 | 63·1 | 55·6 | 14·15 | 186·7 (170·6) | 146·0 | 31·44 (28·74) | 36·9 |

#### (B) Whole-cohort characteristics by snapshot year

| Characteristic | 2012 (baseline) | 2016 | 2019 | 2021 |
| --- | ---: | ---: | ---: | ---: |
| Patients (n) | 102,934 | 101,091 | 99,466 | 98,034 |
| Mean age (years) | 53·9 | 57·9 | 60·9 | 62·9 |
| SD age (years) | 1·4 | 1·4 | 1·4 | 1·4 |
| Female (%) | 49·2 | 49·3 | 49·5 | 49·6 |
| Mean number of long-term conditions | 0·12 | 1·03 | 1·35 | 1·55 |
| SD number of long-term conditions | 0·42 | 1·53 | 1·83 | 1·99 |
| Mean dispensed drugs | 3·88 | 4·41 | 4·73 | 4·66 |
| Any travel in year (%) | 65·6 | 67·9 | 69·5 | 68·9 |
| Mean travel-generating visits | 9·4 | 10·7 | 12·1 | 12·4 |
| Mean travel distance (km per PY) | 51·0 | 57·9 | 65·6 | 66·1 |
| Mean travel carbon (kg $CO_2e$ per PY) | 8·59 | 9·75 | 11·05 | 11·13 |

#### (C) Recorded ethnicity (whole cohort)

| Recorded ethnicity | Patients (n) | % |
| --- | ---: | ---: |
| Unknown | 55,512 | 53·93 |
| White | 47,009 | 45·67 |
| Other | 351 | 0·34 |
| African, Caribbean or Black | 62 | 0·06 |

Descriptive values per patient-year with patient-years without travel included as zero; no model. Travel distance includes return legs (emergency admissions one way); carbon = distance × 0·16844 kg $CO_2e$/km. Age is calendar year minus birth year. The number of long-term conditions counts conditions from the 77-label index (63 counted conditions) established before the start of the year. The 2012 values are affected by baseline data accrual (very few patients have recorded conditions in the entry year) and are not a like-for-like comparison with later snapshots. Ethnicity was recorded for 46·1% of the cohort and is reported as a completeness measure only. PY=patient-year.

### Table S4. Model estimates for the association between number of long-term conditions and healthcare-travel carbon, calibration, and the revision of the multimorbidity index

#### (A) Primary model (total association)

| Number of long-term conditions (*vs* 0) | Participation risk ratio (95% CI) | Intensity ratio (95% CI) | Tweedie rate ratio (95% CI) |
| --- | --- | --- | --- |
| 1 | 2·16 (2·14–2·17) | 1·58 (1·56–1·60) | 3·39 (3·35–3·44) |
| 2 | 2·27 (2·26–2·29) | 2·19 (2·16–2·23) | 4·96 (4·89–5·04) |
| 3 | 2·31 (2·30–2·33) | 2·82 (2·77–2·86) | 6·47 (6·36–6·58) |
| 4 | 2·34 (2·32–2·36) | 3·38 (3·32–3·45) | 7·86 (7·71–8·01) |
| 5+ | 2·35 (2·33–2·37) | 4·60 (4·51–4·70) | 10·72 (10·50–10·95) |

#### (B) Model additionally adjusted for annual prescription volume (secondary; association conditional on prescription volume)

| Number of long-term conditions (*vs* 0) | Participation risk ratio (95% CI) | Intensity ratio (95% CI) | Tweedie rate ratio (95% CI) |
| --- | --- | --- | --- |
| 1 | 1·048 (1·046–1·051) | 1·29 (1·28–1·31) | 1·42 (1·40–1·44) |
| 2 | 1·043 (1·041–1·045) | 1·47 (1·44–1·49) | 1·60 (1·57–1·63) |
| 3 | 1·044 (1·042–1·047) | 1·71 (1·68–1·75) | 1·87 (1·83–1·91) |
| 4 | 1·046 (1·043–1·049) | 1·97 (1·93–2·01) | 2·17 (2·11–2·22) |
| 5+ | 1·045 (1·043–1·048) | 2·61 (2·55–2·66) | 2·85 (2·78–2·93) |

#### (C) Model summaries

| Model | Patient-years | Travelling patient-years (intensity model) | Profiled Tweedie power p | 5+ *vs* 0 Tweedie rate ratio (95% CI) | Heuristic E-value (point) | Heuristic E-value (confidence limit) |
| --- | ---: | ---: | ---: | --- | ---: | ---: |
| Primary model (total association) | 1,007,131 | 681,957 | 1·433 | 10·72 (10·50–10·95) | 20·93 | 20·48 |
| Adjusted for prescription volume (secondary) | 1,007,131 | 681,957 | 1·396 | 2·85 (2·78–2·93) | 5·15 | 5·00 |

#### (D) Calibration of the primary Tweedie model: observed and fitted mean carbon

| Grouping | Group | Patient-years | Observed mean (kg $CO_2e$ per PY) | Fitted mean (kg $CO_2e$ per PY) | Observed/fitted |
| --- | --- | ---: | ---: | ---: | ---: |
| Overall | All | 1,007,130 | 9·78 | 9·81 | 0·996 |
| Long-term conditions | 0 | 573,785 | 4·03 | 4·02 | 1·003 |
| Long-term conditions | 1 | 185,880 | 11·78 | 11·85 | 0·994 |
| Long-term conditions | 2 | 107,875 | 16·41 | 16·50 | 0·994 |
| Long-term conditions | 3 | 60,065 | 20·80 | 20·91 | 0·995 |
| Long-term conditions | 4 | 35,395 | 24·77 | 24·87 | 0·996 |
| Long-term conditions | 5+ | 44,135 | 32·78 | 32·97 | 0·994 |
| Decile of fitted value | 1 | 100,715 | 2·69 | 2·73 | 0·986 |
| Decile of fitted value | 2 | 100,715 | 2·95 | 3·04 | 0·968 |
| Decile of fitted value | 3 | 100,715 | 3·26 | 3·35 | 0·974 |
| Decile of fitted value | 4 | 100,715 | 3·72 | 3·65 | 1·021 |
| Decile of fitted value | 5 | 100,715 | 5·17 | 5·11 | 1·012 |
| Decile of fitted value | 6 | 100,715 | 8·17 | 7·66 | 1·066 |
| Decile of fitted value | 7 | 100,715 | 10·98 | 10·83 | 1·014 |
| Decile of fitted value | 8 | 100,715 | 14·03 | 13·97 | 1·004 |
| Decile of fitted value | 9 | 100,715 | 18·40 | 18·77 | 0·980 |
| Decile of fitted value | 10 | 100,715 | 28·41 | 29·01 | 0·979 |

#### (E) Revision of the multimorbidity index (earlier version *vs* the index used here)

| Year or period | Patient-years | Mean count, earlier index | Mean count, revised index | Patient-years in a different category (%) |
| --- | ---: | ---: | ---: | ---: |
| 2012 | 102,935 | 0·13 | 0·12 | 3·1 |
| 2013 | 102,515 | 0·61 | 0·42 | 20·4 |
| 2014 | 102,055 | 0·95 | 0·72 | 22·2 |
| 2015 | 101,580 | 1·22 | 0·91 | 25·2 |
| 2016 | 101,090 | 1·41 | 1·03 | 27·8 |
| 2017 | 100,585 | 1·59 | 1·14 | 30·0 |

| Year or period | Patient-years | Mean count, earlier index | Mean count, revised index | Patient-years in a different category (%) |
| --- | ---: | ---: | ---: | ---: |
| 2018 | 100,050 | 1·75 | 1·25 | 31·8 |
| 2019 | 99,465 | 1·92 | 1·35 | 33·3 |
| 2020 | 98,825 | 2·08 | 1·46 | 34·7 |
| 2021 | 98,035 | 2·19 | 1·55 | 35·1 |
| **2014–2021 pooled** | **801,685** | **1·63** | **1·17** | **30·0** |

Pooled 2014–2021: patient-years with no condition 44·4% (earlier) and 50·6% (revised); with five or more conditions 10·9% and 5·4%. 5+ *vs* 0 estimates with every other analysis step held equal (pharmacy trips dated by dispensing date): earlier index, Tweedie rate ratio 11·99 (11·77–12·22), participation risk ratio 2·70, intensity ratio 4·49; revised index, 10·37 (10·16–10·60), 2·35 and 4·46. Patient-year counts in panels D and E are rounded to the nearest 5 for disclosure control, each cell independently, so they need not sum exactly: in panel D the overall 1,007,130 is the rounded display of the cohort’s 1,007,131 patient-years (table S2), and the category and decile counts sum to 1,007,135 and 1,007,150.

Participation: modified-Poisson model (log link, robust variance) for any travel in the year. Intensity: Gamma log-link model for distance among patient-years with travel. Tweedie: compound Poisson–Gamma model on the full outcome including zeros. E-values in panel C are heuristic (Supplementary Methods S5.5). Participation and intensity ratios come from separately fitted conditional models and are reported as model-based associations for each margin; their product (10·82 for 5+ *vs* 0) is not an exact decomposition of the marginal Tweedie rate ratio (10·72). All models adjusted for age, sex and calendar year; the intensity and Tweedie models included a log(person-time) offset and the participation model none (Supplementary Methods S5); model B additionally adjusts for categorised annual prescription volume (S6). 95% CIs are cluster-robust on patient. Ratios are identical on the distance and carbon scales. Estimates for the adjustment covariates are not reported.

### Table S5. Illustrative population scenarios and transport-mode scenarios

#### (A) Illustrative annual scenarios by geography, age band and transport mode (population × cohort mean; not estimates)

| Geography | Population | Transport scenario | Mean carbon (kg $CO_2e$ per PY) | Illustrative scenario (t $CO_2e$ per year) |
|---|---:|---|---:|---:|
| NHS GGC, aged ≥50 | 439,141 | Average car (reference) | 9·78 | 4,293 |
| NHS GGC, aged ≥50 | 439,141 | Emergency-arrival mode mix | 6·20 | 2,724 |
| NHS GGC, aged ≥50 | 439,141 | Local bus | 6·83 | 3,001 |
| NHS GGC, aged ≥50 | 439,141 | Electric car | 2·92 | 1,282 |
| NHS GGC, aged ≥50 | 439,141 | Light rail | 1·66 | 729 |
| NHS GGC, aged 50–64 | 241,232 | Average car (reference) | 9·78 | 2,358 |
| NHS GGC, aged 50–64 | 241,232 | Emergency-arrival mode mix | 6·20 | 1,497 |
| NHS GGC, aged 50–64 | 241,232 | Local bus | 6·83 | 1,649 |
| NHS GGC, aged 50–64 | 241,232 | Electric car | 2·92 | 704 |
| NHS GGC, aged 50–64 | 241,232 | Light rail | 1·66 | 401 |
| Scotland, aged ≥50 | 2,222,850 | Average car (reference) | 9·78 | 21,732 |
| Scotland, aged ≥50 | 2,222,850 | Emergency-arrival mode mix | 6·20 | 13,790 |
| Scotland, aged ≥50 | 2,222,850 | Local bus | 6·83 | 15,191 |
| Scotland, aged ≥50 | 2,222,850 | Electric car | 2·92 | 6,491 |
| Scotland, aged ≥50 | 2,222,850 | Light rail | 1·66 | 3,691 |
| Scotland, aged 50–64 | 1,170,412 | Average car (reference) | 9·78 | 11,443 |
| Scotland, aged 50–64 | 1,170,412 | Emergency-arrival mode mix | 6·20 | 7,261 |
| Scotland, aged 50–64 | 1,170,412 | Local bus | 6·83 | 7,998 |
| Scotland, aged 50–64 | 1,170,412 | Electric car | 2·92 | 3,418 |
| Scotland, aged 50–64 | 1,170,412 | Light rail | 1·66 | 1,944 |

#### (B) Cohort-level carbon by transport scenario (all 1,007,131 patient-years)

| Transport scenario | Mean carbon (kg $CO_2e$ per PY) | Median carbon (kg $CO_2e$ per PY) | SD (kg $CO_2e$ per PY) | Cohort total over follow-up (t $CO_2e$) | % of reference scenario |
|---|---:|---:|---:|---:|---:|
| Average car (reference) | 9·78 | 4·44 | 16·79 | 9,846 | 100·0 |
| Emergency-arrival mode mix | 6·20 | 2·81 | 10·65 | 6,248 | 63·5 |
| Local bus | 6·83 | 3·10 | 11·74 | 6,883 | 69·9 |
| Electric car | 2·92 | 1·32 | 5·01 | 2,941 | 29·9 |
| Light rail | 1·66 | 0·75 | 2·85 | 1,672 | 17·0 |

#### (C) Mean carbon (kg $CO_2e$ per PY) by number of long-term conditions and transport scenario (all patient-years)

| Number of long-term conditions | Patient-years | Average car (reference) | Emergency-arrival mode mix | Local bus | Electric car | Light rail |
|---|---:|---:|---:|---:|---:|---:|
| 0 | 573,786 | 4·03 | 2·56 | 2·82 | 1·20 | 0·69 |
| 1 | 185,878 | 11·78 | 7·47 | 8·23 | 3·52 | 2·00 |
| 2 | 107,873 | 16·41 | 10·41 | 11·47 | 4·90 | 2·79 |
| 3 | 60,064 | 20·80 | 13·20 | 14·54 | 6·21 | 3·53 |
| 4 | 35,397 | 24·77 | 15·72 | 17·31 | 7·40 | 4·21 |
| 5+ | 44,133 | 32·78 | 20·80 | 22·91 | 9·79 | 5·57 |

#### (D) Mean chained carbon (kg $CO_2e$ per PY, average car) split into community pharmacy and non-pharmacy contacts, by number of long-term conditions (all patient-years)

| Number of long-term conditions | Total | Community pharmacy | Non-pharmacy (hospital-based contacts) |
|---|---:|---:|---:|
| 0 | 4·03 | 1·55 | 2·49 |
| 1 | 11·78 | 5·24 | 6·54 |
| 2 | 16·41 | 7·43 | 8·98 |
| 3 | 20·80 | 9·49 | 11·31 |
| 4 | 24·77 | 11·47 | 13·29 |
| 5+ | 32·78 | 14·57 | 18·21 |
| Ratio, 5+ *vs* 0 | 8·1 | 9·4 | 7·3 |

#### (E) Per-contact travel carbon by visit type (average car; outcome rules applied to every contact, before same-day scaling of hospital distance)

| Visit type | Mean kg $CO_2e$ per PY | Total, t $CO_2e$ | Share of unscaled total |
| --- | ---: | ---: | ---: |
| Community pharmacy | 4·25 | 4,282 | 40·2% |
| Investigations | 2·89 | 2,910 | 27·3% |
| Out-patient | 2·35 | 2,369 | 22·2% |
| Emergency | 0·49 | 495 | 4·6% |
| Day case | 0·34 | 346 | 3·2% |
| Inpatient admission | 0·26 | 262 | 2·5% |
| **All visit types** | **10·59** | **10,664** | **100%** |

Populations are National Records of Scotland mid-2022 estimates. Panel A is illustrative scenario arithmetic (population × cohort mean carbon), not an estimate: it assumes that the rate of a single-board cohort born 1956–1960 applies to the whole age band, and its dominant uncertainties (emission factor, travel proxy, transport mode by age, representativeness and the patients without recorded contact) are unquantified, so no interval is shown. Alternative scenarios replace the reference emission factor (Supplementary Methods S9); the emergency-arrival mode mix is an illustrative scenario derived from recorded emergency-department arrival modes. The cohort total in panel B is cumulative over follow-up (about 985 t per year). Because each scenario multiplies all distances by one constant, the ratio between multimorbidity categories is identical across these uniform scenarios (panel C); with category-specific factors from recorded emergency arrival modes it is 7·6 rather than 8·1 (S4.9). In panel D, pharmacy carbon is not chained, so its mean equals the per-contact pharmacy component, and non-pharmacy carbon is the chained total minus pharmacy (derived by arithmetic; unadjusted, descriptive; the adjusted non-pharmacy model is in table S6). Panel E applies the outcome’s own rules to every contact (inpatient-stay laboratory contacts excluded; one leg for an admitted emergency attendance) but precedes the same-day scaling of hospital distance, so it sums to 10,664 t against the analysed 9,846 t; its shares are not shares of the analysed total. Panel A figures are scenarios, not measured national totals. NHS GGC=NHS Greater Glasgow & Clyde. PY=patient-year.

#### Table S6. Sensitivity analyses for the 5+ *vs* 0 contrast

| Analysis | Patient-years | Participation risk ratio | Intensity ratio | Tweedie rate ratio (95% CI) | Profiled Tweedie power p | Mean carbon (kg $CO_2e$ per PY) |
| --- | ---: | ---: | ---: | --- | ---: | ---: |
| Primary analysis | 1,007,131 | 2·35 | 4·60 | 10·72 (10·50–10·95) | 1·433 | 9·78 |
| Pharmacy distance 1·0 km | 1,007,131 | 2·35 | 4·44 | 10·36 (10·12–10·61) | 1·482 | 8·18 |
| Pharmacy distance 2·5 km | 1,007,131 | 2·35 | 4·78 | 11·10 (10·89–11·31) | 1·384 | 12·17 |
| Pharmacy distance reduced uniformly by 30% (home-delivery scenario) | 1,007,131 | 2·35 | 4·48 | 10·44 (10·21–10·69) | 1·469 | 8·50 |
| Pharmacy trips capped at 12 per year | 1,007,131 | 2·35 | 3·56 | 8·24 (8·05–8·44) | 1·420 | 8·39 |
| Pharmacy trips capped at 6 per year | 1,007,131 | 2·35 | 3·43 | 7·94 (7·73–8·16) | 1·445 | 7·30 |
| Care-home pharmacy dispensing excluded | 1,007,131 | 2·35 | 4·58 | 10·65 (10·43–10·88) | 1·433 | 9·75 |
| Pharmacy trips dated by dispensing date (no month-end correction) | 1,007,131 | 2·35 | 4·46 | 10·37 (10·16–10·60) | 1·433 | 9·59 |
| Pharmacy excluded (non-pharmacy carbon) | 1,007,131 | 3·51 | 2·70 | 9·38 (9·09–9·69) | 1·482 | 5·52 |
| Inpatient-stay laboratory contacts added back (approximate) | 1,007,131 | 2·35 | 5·18 | 11·83 (11·55–12·12) | 1·469 | 10·73 |
| No record-to-travel-day scaling (unscaled hospital distance) | 1,007,131 | 2·35 | 4·77 | 11·11 (10·86–11·36) | 1·457 | 10·59 |
| Standalone investigation dates at community distance, 1 km | 1,007,131 | 2·35 | 4·73 | 11·00 (10·78–11·22) | 1·420 | 7·82 |
| Standalone investigation dates at community distance, 2 km | 1,007,131 | 2·35 | 4·72 | 10·96 (10·75–11·18) | 1·408 | 8·10 |
| Standalone investigation dates at community distance, 5 km | 1,007,131 | 2·35 | 4·68 | 10·88 (10·68–11·10) | 1·408 | 8·94 |
| Decedents’ death-years excluded | 1,001,397 | 2·36 | 4·51 | 10·62 (10·39–10·84) | 1·420 | 9·68 |
| 2020–2021 excluded (COVID-19) | 810,274 | 2·23 | 4·73 | 10·47 (10·23–10·72) | 1·420 | 9·63 |
| Entry year (2012) excluded | 904,197 | 2·39 | 4·56 | 10·80 (10·58–11·03) | 1·420 | 9·91 |
| 2012–2013 excluded (post-accrual estimate) | 801,684 | 2·45 | 4·50 | 10·95 (10·72–11·19) | 1·408 | 10·04 |
| Always-alive subcohort | 972,000 | 2·38 | 4·42 | 10·51 (10·29–10·75) | 1·408 | 9·20 |
| Patients without recorded contact excluded | 807,385 | 1·45 | 4·60 | 6·65 (6·51–6·79) | 1·494 | 12·20 |
| Person-time censored 2 years after last record | 790,350 | 1·37 | 4·60 | 6·34 (6·21–6·48) | 1·506 | 12·46 |

Each row re-estimates the 5+ *vs* 0 contrast with the primary specification (Supplementary Methods S5, S7); 95% CIs (Tweedie) are cluster-robust on patient. Pharmacy distances are one way per dispensing day (primary 1·6 km). The 30% home-delivery analysis is a uniform 30% reduction in every patient-year’s pharmacy distance, not removal of individual dispensing days. In the pharmacy-distance and pharmacy-trip-cap analyses the participation risk ratio equals that of the primary analysis because these analyses change distance but not whether a year involves travel. These analyses change only the pharmacy component (hospital-based contacts 5·52 kg $CO_2e$ per patient-year throughout), so the pharmacy share of mean carbon was 43·5% in the primary analysis, 32·5% (1·0 km), 54·6% (2·5 km), 35·0% (30% home delivery) and 34·2% (12-trip cap), by arithmetic on the mean-carbon column. None of them uses observed journeys. The analyses of patients without recorded contact are scenario sensitivity analyses under extreme assumptions about these patients (excluding them; censoring person-time 2 years after a patient’s last record); they condition on the outcome, are not corrections and treat absence of records as departure, so they cannot identify out-migration (censoring also truncates the later person-time of patients who had contact) (Supplementary Methods S1). The always-alive subcohort comprises the 97,200 patients who survived to the end of follow-up. PY=patient-year.

#### Table S7. Additional checks: source of component distances, and imaging records by year

##### (A) Source of the distance, by component (patient-years with trips in that component)

| Component | Source of the distance | Patient-years | % of patient-years with trips | % of the component’s distance |
| --- | --- | ---: | ---: | ---: |
| Out-patient (clinic) | Own record | 305,480 | 99·7 | 99·8 |
| Out-patient (clinic) | Patient’s records in other years | 880 | 0·3 | 0·2 |
| Out-patient (clinic) | Cohort median | 100 | 0·0 | 0·0 |
| Admission | Own record | 133,875 | 99·8 | 99·9 |
| Admission | Patient’s records in other years | 185 | 0·1 | 0·1 |
| Admission | Cohort median | 35 | 0·0 | 0·0 |
| Investigations (laboratory; proxy) | Own record | 219,685 | 54·6 | 70·7 |
| Investigations (laboratory; proxy) | Patient’s records in other years | 164,370 | 40·8 | 27·1 |
| Investigations (laboratory; proxy) | Cohort median | 18,370 | 4·6 | 2·2 |
| Emergency department (proxy) | Own record | 99,300 | 67·6 | 70·0 |
| Emergency department (proxy) | Patient’s records in other years | 42,850 | 29·2 | 27·5 |
| Emergency department (proxy) | Cohort median | 4,650 | 3·2 | 2·4 |

##### (B) Imaging records and mean carbon by calendar year

| Year | Patient-years | Imaging dates per patient-year | Patient-years with any imaging date (%) | Mean carbon, observed (kg $CO_2e$ per PY) | Mean carbon with every imaging date removed (kg $CO_2e$ per PY) |
| --- | ---: | ---: | ---: | ---: | ---: |
| 2012 | 102,935 | 0·000 | 0·0 | 8·594 | 8·594 |
| 2013 | 102,515 | 0·000 | 0·0 | 8·879 | 8·879 |
| 2014 | 102,055 | 0·000 | 0·0 | 8·997 | 8·997 |
| 2015 | 101,580 | 0·000 | 0·0 | 9·206 | 9·206 |
| 2016 | 101,090 | 0·000 | 0·0 | 9·753 | 9·753 |
| 2017 | 100,585 | 0·000 | 0·0 | 10·046 | 10·046 |
| 2018 | 100,050 | 0·000 | 0·0 | 10·597 | 10·597 |
| 2019 | 99,465 | 0·000 | 0·0 | 11·054 | 11·054 |
| 2020 | 98,825 | 0·000 | 0·0 | 9·625 | 9·625 |
| 2021 | 98,035 | 0·000 | 0·0 | 11·129 | 11·129 |

##### (C) Kitagawa decomposition, 2013 *vs* 2019 (kg $CO_2e$ per PY), with and without imaging trips

| Outcome | Composition effect | Rate effect | Total change |
| --- | ---: | ---: | ---: |
| Observed (primary outcome) | +6·047 | −3·872 | +2·175 |
| Every imaging date removed as a separate trip | +6·047 | −3·872 | +2·175 |

Additional sensitivity analyses run on the same analysis dataset (Supplementary Methods S4.10); each script first reproduced the primary estimates exactly. Panel A: patient-years with at least one trip in the component, classified by where that component’s distance came from; distance shares are of the component’s distance before same-day scaling. For out-patient and admission records the own record is the distance supplied with the record; for investigations and emergency attendances, which have no recorded destination, it is the patient’s same-year admission (SMR01) distance, a proxy by design. Panel B: the extract contains no imaging dates in any year, so removing them changes no annual mean; observed 2019 − 2013 = 11·054 − 8·879 kg $CO_2e$ per PY, equal to the total change in panel C. Patient-year counts are rounded to the nearest 5 for disclosure control (yearly patient-years in panel B sum to 1,007,135, against 1,007,131 in table S2). PY=patient-year.

### Supplementary Figures

#### Figure S1. Participation and intensity of healthcare travel by calendar year

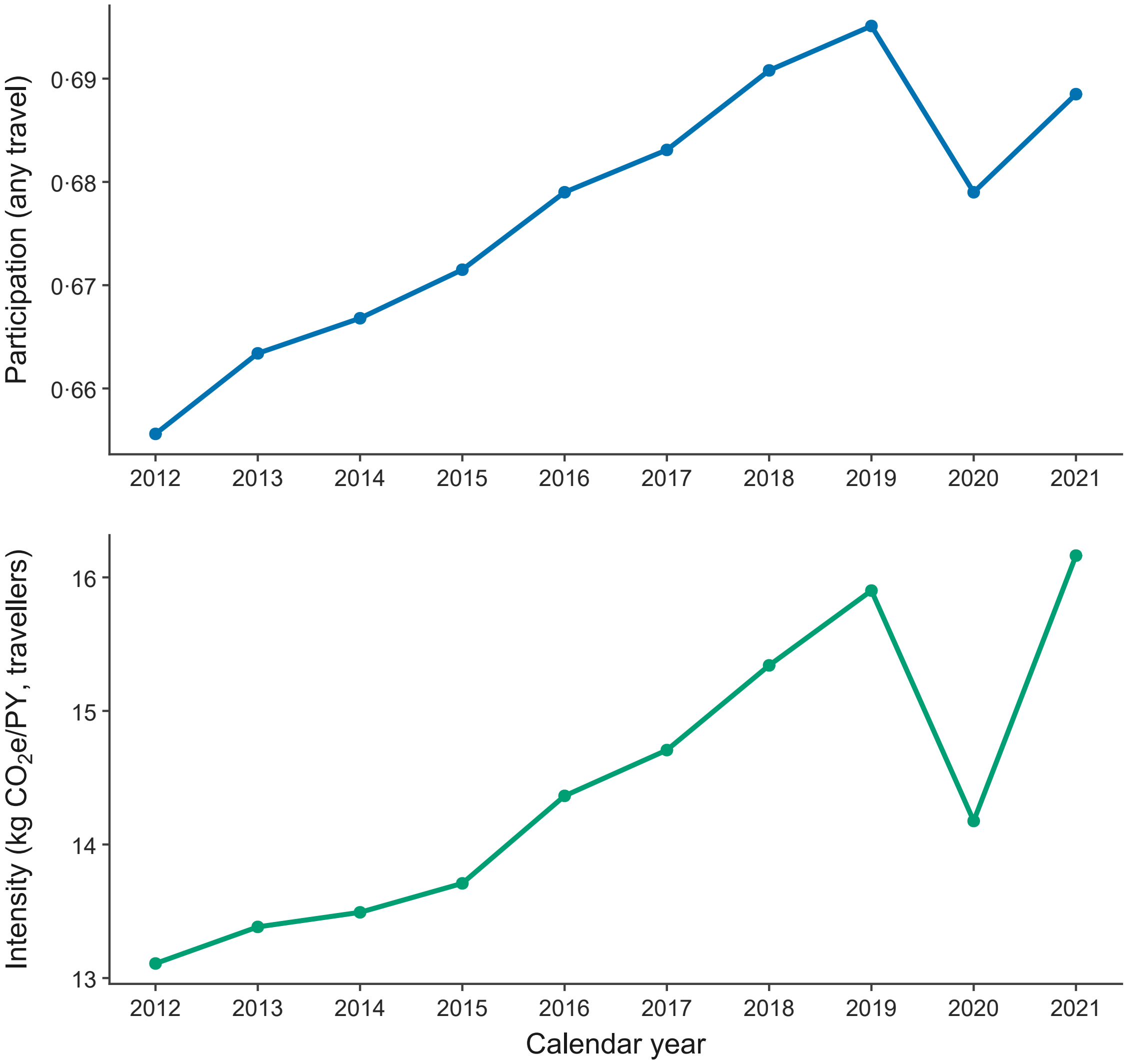



Top: participation — proportion of patient-years with any travel-generating contact (y-axis) — by calendar year (x-axis), 2012–2021. Bottom: intensity — mean healthcare-travel carbon among patient-years with any travel (kg $CO_2$e per patient-year, y-axis). Whole cohort, all patient-years in each year; descriptive, no intervals. Participation rose from 0·656 (2012) to 0·695 (2019), fell to 0·679 in 2020 and was 0·689 in 2021; intensity rose from 13·11 to 15·90 kg $CO_2$e per patient-year (2012–2019), fell to 14·18 in 2020 and was 16·16 in 2021. The product of participation and intensity equals the mean carbon in each year. The 2012 values are affected by baseline data accrual. $CO_2$e=carbon dioxide equivalent.

**Figure S2. Two-part and Tweedie estimates of the association between number of long-term conditions and healthcare-travel carbon**

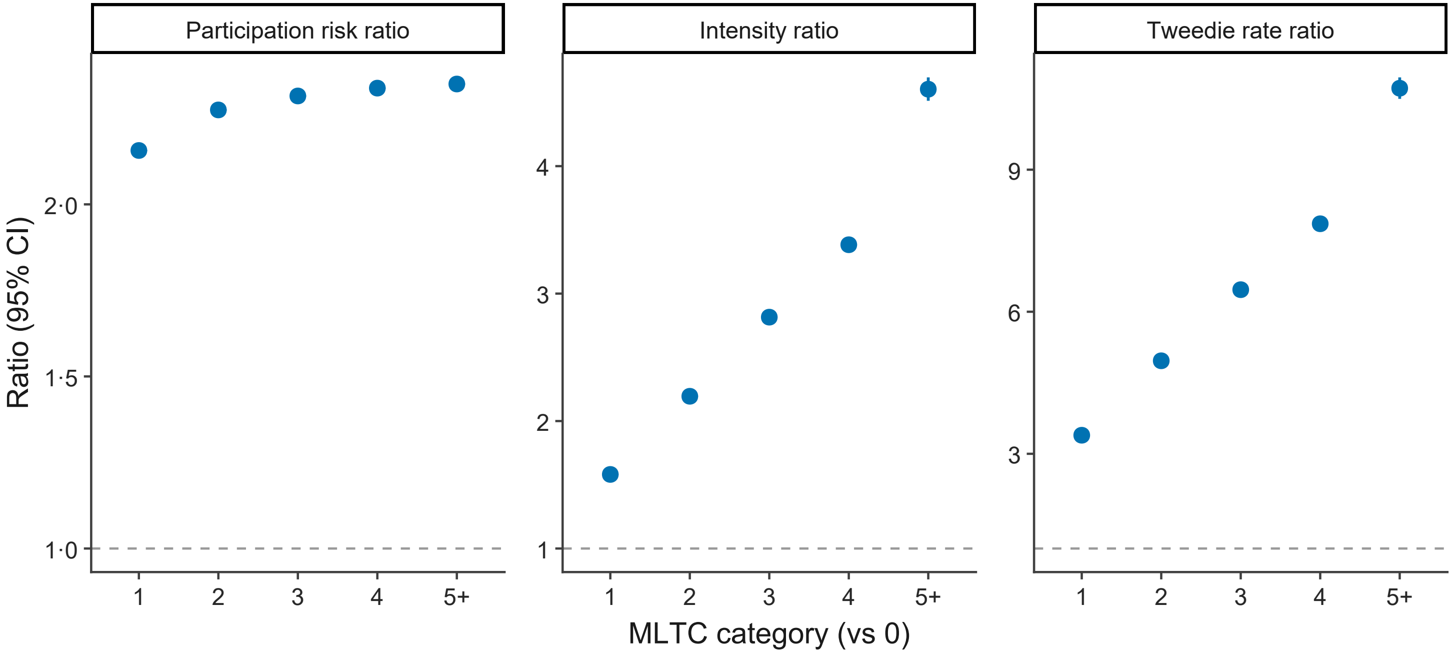


Adjusted ratios (y-axis; separate scale per panel) for one, two, three, four and five or more long-term conditions *vs* none (x-axis): left, participation risk ratio (modified-Poisson model for any travel); centre, intensity ratio (Gamma log-link model for distance among patient-years with travel); right, Tweedie marginal rate ratio (compound Poisson–Gamma model on the full outcome, profiled power $p=1·433$). All models adjusted for age, sex and calendar year; the intensity and Tweedie models included a log(person-time) offset and the participation model none; points are estimates and vertical bars are cluster-robust 95% CIs, which are narrower than the plotting symbols. Dashed line, ratio of 1. 1,007,131 patient-years. Values are listed in table 2 and appendix table S4.

**Figure S3. Hospital record-to-travel-day ratio by number of long-term conditions**

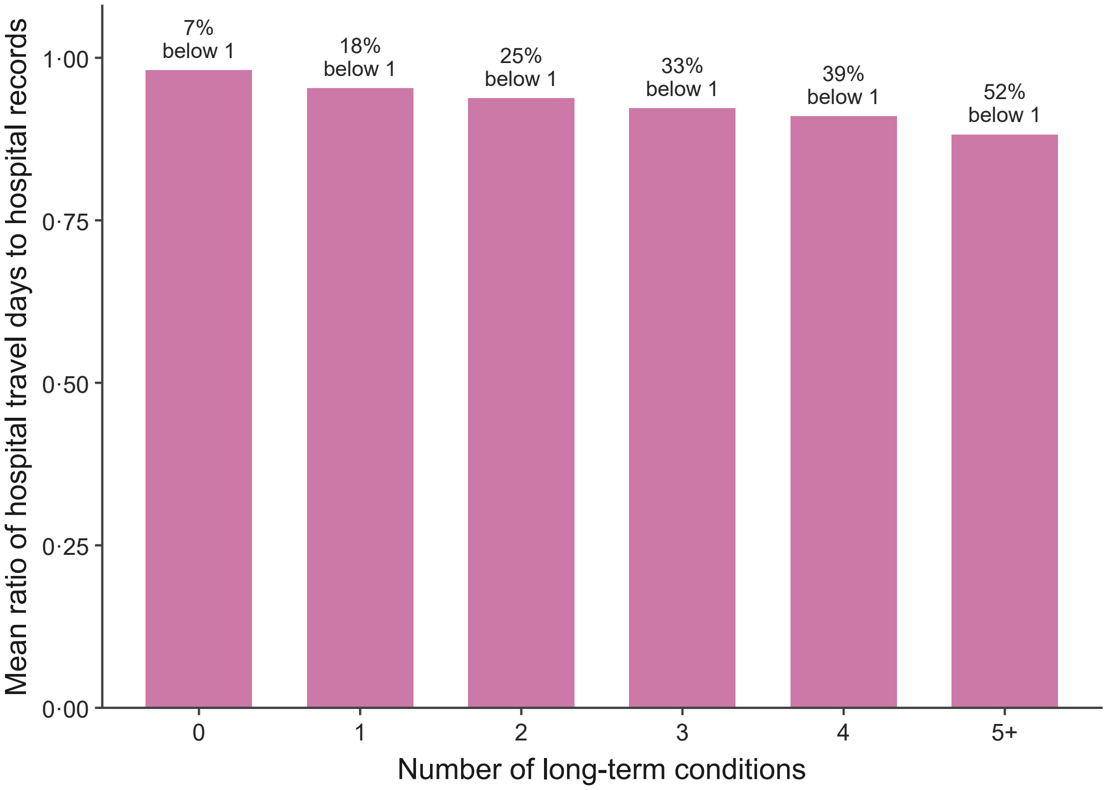


Bars show the mean chaining ratio (unique hospital travel days, including admission dates, ÷ hospital records, capped at 1; y-axis) by number of long-term conditions (x-axis), across all patient-years; labels give the percentage of patient-years with a ratio below 1. A ratio below 1 means more hospital records than travel dates; it partly reflects several records per attendance and records without a matched travel date, so it does not show that patients combined separate appointments. The ratio scales hospital distance for same-day attendance at several services; community pharmacy is not chained. Patient-years without hospital contact are assigned a ratio of 1, which dominates the no-condition category. Mean ratio 0·98 with no conditions (7·0% of patient-years with a ratio below 1), falling to 0·88 with five or more (52·3%). Chaining is inferred from same-day co-occurrence and cannot distinguish intentional from coincidental consolidation.

### References

References in this appendix are numbered in order of mention in the appendix, separately from the main-text reference list.


1. Department for Business, Energy & Industrial Strategy. Greenhouse gas reporting: conversion factors 2021. London: Department for Business, Energy & Industrial Strategy, 2021. https://www.gov.uk/government/publications/greenhouse-gas-reporting-conversion-factors-2021 (accessed 8 October 2026).
2. Olsen JR, Nicholls N, Tran TQB, et al. Transition towards healthcare ‘net zero’: modelling condition-specific patient travel carbon emission estimations by transport mode in a retrospective population-based cohort study, Greater Glasgow, UK. BMJ Open 2025; 15: e107016. doi:10.1136/bmjopen-2025-107016.
