## Supplementary material for "The healthcare-travel carbon burden of multimorbidity in secondary care, investigations and community dispensing: a closed-cohort study of one million patient-years in NHS Greater Glasgow & Clyde": STROBE/RECORD Checklist

### STROBE and RECORD reporting checklist

**Study design:** Cohort study using routinely collected health data (retrospective closed cohort, NHS Greater Glasgow & Clyde Safe Haven). The population-burden extrapolation (Supplementary Methods S9) is a descriptive scaling exercise reported alongside the cohort analysis.

**Date:** 21 November 2026

Locations refer to section headings, tables and figures of the submission files (M = manuscript; T = tables file; F = figures file; S = supplementary appendix).

| Item | Topic | Recommendation (brief) | Reported | Location |
| --- | --- | --- | --- | --- |
| 1a | Title and abstract | Indicate study design with a common term in title or abstract | Yes | M Title (“closed-cohort study”); M Abstract, Methods (“retrospective closed cohort”) |
| 1b | Title and abstract | Informative, balanced summary of what was done and found | Yes | M Abstract (Background, Methods, Findings, Interpretation) |
| RECORD 1.1 | Title and abstract | Specify type of data used (and database names) in title or abstract | Yes | M Abstract, Methods (“linked hospital, emergency-department, laboratory-investigation and community-dispensing records”; deaths also reported); dataset names (SMR00, SMR01, SMR04, SCI-Store, NRS) given in M Methods, Data sources, linkage and multimorbidity, and S S2 |
| RECORD 1.2 | Title and abstract | Give geographic region and timeframe in abstract | Yes | M Abstract, Methods (NHS Greater Glasgow & Clyde adult residents; “analysed over 2012–2021”); exact dates (1 January 2012 to 31 January 2022) in M Methods, Study design and cohort |
| RECORD 1.3 | Title and abstract | State in title or abstract that databases were linked | Yes | M Abstract, Methods (“linked hospital, emergency-department, laboratory-investigation and community-dispensing records”) |
| 2 | Background/rationale | Explain scientific background and rationale | Yes | M Research in context (Evidence before this study, including the search from inception to Oct 8, 2026); M Introduction, paragraphs 1–2 (background and rationale), paragraph 3 (gap and approach) |
| 3 | Objectives | State specific objectives, including hypotheses | Yes | M Introduction, paragraph 3 (gap and approach) |
| 4 | Study design | Present key elements of study design early | Yes | M Methods, Study design and cohort; F Figure 1; S S1 |
| 5 | Setting | Describe setting, locations, dates of recruitment, follow-up, data collection | Yes | M Methods, Study design and cohort; F Figure 1A; S S1 |
| 6a | Participants | Eligibility, sources and methods of selection; follow-up methods | Yes | M Methods, Study design and cohort (born 1956–1960, resident NHS GGC, entry 1 January 2012, follow-up to 31 January 2022 or death) |
| 6b | Participants | Matched studies: matching criteria and number exposed/unexposed | N/A | Unmatched cohort design |
| RECORD 6.1 | Participants | Describe codes/algorithms used to select the study population in detail | Partial | M Methods, Study design and cohort; S S1 (birth-year window from CHI-based demographic register, no further criteria) |
| RECORD 6.2 | Participants | Reference validation of selection codes/algorithms, or explain absence | Yes | M Discussion, Limitations and S S3 (the ICD-10, BNF and Charlson condition definitions, with OPCS-4 codes used only for corroboration, have not been independently validated against clinical records; some misclassification of morbidity may be likely) |
| RECORD 6.3 | Participants | Linkage flow diagram with numbers linked at each stage | Partial | F Figure 1A (linked sources and patients alive/deaths per year) |
| 7 | Variables | Define outcomes, exposures, predictors, confounders, effect modifiers; diagnostic criteria | Yes | M Methods, Data sources, linkage and multimorbidity; Distance and carbon; Statistical analyses (age, sex, calendar year; prescription volume as a potential mediator, conditional association only); S S3, S4, S6 |
| RECORD 7.1 | Variables | Complete list of codes/algorithms for all variables, or where to find it | Yes | Every condition label’s ICD-10, BNF and Charlson routes, OPCS-4 corroboration codes, rule and how it enters the multimorbidity count (S Table S1; 77 labels, 63 counted conditions; cited in M Methods, Data sources, linkage and multimorbidity); revision from the earlier index (S S3, S Table S4E); machine-readable definitions with the analysis code |
| 8 | Data sources/measurement | Sources and methods of assessment for each variable | Yes | M Methods, Data sources, linkage and multimorbidity; Distance and carbon (source of each component distance); S S2, S4, S4.10 (additional checks: no imaging records in any year; distance sources); S Table S7 |
| 9 | Bias | Describe efforts to address potential sources of bias | Yes | M Methods, Statistical analyses (exploratory E-values reported in the supplement only, S5.5, where their scope is stated; calibration; second paragraph, sensitivity analyses); M Methods, Data sources, linkage and multimorbidity (start-of-year cutoff); S S10 (closed cohort, start-of-year cutoff, entry-year under-ascertainment); S S1 and M Results, Patients without recorded contact; S S5.5, S5.6 and S Table S4D (E-values; calibration); S S7; S Table S6 |
| 10 | Study size | Explain how study size was arrived at | Yes | M Methods, Study design and cohort; S S1 (no further inclusion or exclusion criteria); S S2 (full population extract available to the project in the Safe Haven; study size fixed by the eligible population; no sample-size calculation) |
| 11 | Quantitative variables | Explain handling of quantitative variables; groupings and why | Partial | M Methods, Data sources, linkage and multimorbidity (count as 0–5+); S S5.3 (age continuous, year as factor); categories of prescription volume (S S6) and rationale for the 5+ top category not given |
| 12a | Statistical methods | Describe all statistical methods, including control for confounding | Yes | M Methods, Statistical analyses; S S5, S6 |
| 12b | Statistical methods | Methods for subgroups and interactions | Partial | M Results, Differences by sex; F Figure 2 (descriptive sex-specific means); sex comparison not described in Methods and no interaction test |
| 12c | Statistical methods | Explain how missing data were addressed | Yes | M Methods, Distance and carbon (missing distances taken from the patient’s own records, the cohort median only where none existed; shares by source reported); M Limitations (ethnicity 46% recorded, not analysed); S S4.1, S4.10; S Table S7A |
| 12d | Statistical methods | Explain how loss to follow-up was addressed | Yes | M Methods, Study design and cohort (person-time ends only at death, out-migration not recorded; primary estimand registered closed-cohort person-time; two pre-specified scenario sensitivity analyses that exclude or censor patients without recorded contact); M Methods, Statistical analyses (log(person-time) offset in the intensity and Tweedie models; decedents’ partial final years included as observed); M Results, Patients without recorded contact (rate ratios 6·65 and 6·34); S S1, S4.8, S7 (death-years excluded; always-alive subcohort; no-contact exclusion and censoring); S S10 (out-migrants not identifiable: person-time retained, out-of-board care not captured); M Discussion, Limitations, paragraph 3 (out-migration not recorded; extreme scenarios condition on the outcome) |
| 12e | Statistical methods | Describe any sensitivity analyses | Yes | M Methods, Statistical analyses, second paragraph (sensitivity analyses); M Results, Sensitivity analyses; S S7; S Table S6 |
| RECORD 12.1 | Statistical methods | Extent of investigators’ access to the database population | Yes | S S1 (analyses inside the NHS GGC Safe Haven; register-defined cohort); S S2 (full population extract available to the project in the Safe Haven used) |
| RECORD 12.2 | Statistical methods | Information on data-cleaning methods | Partial | S S3 (label deduplication); S S4 (distance carry-across and median imputation, inpatient-stay laboratory exclusion including psychiatric stays, month-end dispensing dates, emergency attendance and admission counted as one journey, virtual contacts, same-day chaining); no general description of record deduplication or implausible-value/date checks |
| RECORD 12.3 | Statistical methods | State whether linkage done; linkage methods and quality evaluation | Partial | M Methods, Data sources, linkage and multimorbidity; S S2 (deterministic person-level linkage on a pseudonymised CHI-based key within the Safe Haven; no probabilistic linkage required); linkage-quality evaluation and linkage rates not reported |
| 13a | Participants | Report numbers at each stage of the study | Yes | M Results, Cohort characteristics; F Figure 1 (102,934 patients; 1,007,131 patient-years; numbers alive per year); T Table 2 footnote (681,957 patient-years with travel; 807,385 and 790,350 patient-years in the no-contact sensitivity analyses); S Table S2 |
| 13b | Participants | Give reasons for non-participation at each stage | Yes | M Methods, Study design and cohort (no exclusions); S Table S2 (deaths per year as the only recorded exit; out-migration not recorded); S S1 (20,000 patients with no recorded contact retained in the primary analysis) |
| 13c | Participants | Consider use of a flow diagram | Yes | F Figure 1 (A study window and attrition; B cohort-to-analysis flow) |
| RECORD 13.1 | Participants | Detailed selection, incl. filtering on data quality, availability and linkage | Partial | M Methods, Study design and cohort; S S1; F Figure 1B (no further criteria applied); not stated whether any individuals lacked a linkable key or records were filtered on data quality |
| 14a | Descriptive data | Characteristics of participants, exposures and confounders | Yes | T Table 1; S Table S3 (A–C); M Results, Cohort characteristics |
| 14b | Descriptive data | Number with missing data for each variable | Partial | S Table S3C (ethnicity 53·93% unknown); S Table S7A (source of every component distance: own record, the patient’s other years or the cohort median, by patient-years and distance); completeness of sex, birth year and postcode not reported |
| 14c | Descriptive data | Summarise follow-up time | Yes | M Methods, Study design and cohort (mean 9·78 patient-years per patient; 1,007,131 patient-years); S S1; S Table S2 |
| 15 | Outcome data | Report outcome events or summary measures over time | Yes | T Table 1; S Tables S2, S3; F Figure 4A, Figure S1; M Results, Cohort characteristics |
| 16a | Main results | Unadjusted and adjusted estimates with precision; confounders adjusted for | Yes | T Table 2; S Table S4; M Results, Multimorbidity and travel carbon (primary analysis); unadjusted means in T Table 1 and F Figure 2 |
| 16b | Main results | Report category boundaries for categorised continuous variables | Yes | T Tables 1, 2 (0, 1, 2, 3, 4, 5+ conditions) |
| 16c | Main results | Translate relative risk into absolute risk where relevant | Yes | T Table 1 (absolute kg CO₂e per patient-year); M Results, “Sensitivity analyses” (pointer to population scenarios); S Table S5 |
| 17 | Other analyses | Report other analyses: subgroups, interactions, sensitivity | Yes | M Results, Differences by sex, Visit-type composition, Temporal decomposition, Sensitivity analyses; F Figures 2–4; S S8; S Tables S4, S6 |
| 18 | Key results | Summarise key results with reference to objectives | Yes | M Discussion, paragraph 1 |
| 19 | Limitations | Discuss limitations, bias and imprecision, with direction and magnitude | Yes | M Discussion, Limitations (five paragraphs: modelled distances; pharmacy-travel assumption; out-migration; condition ascertainment and shared data sources; residual confounding, calibration, generalisability) |
| RECORD 19.1 | Limitations | Implications of using data not created for the research question | Yes | M Discussion, Limitations, paragraphs 1–5 (modelled distances, no imaging records in any year so imaging travel not captured, cumulative ascertainment, the community-pharmacy journey assumption, unvalidated condition definitions, shared data sources for ascertainment and pharmacy travel, changes in coding and recording practice including during COVID-19, out-migration not identified, residual confounding, ethnicity recorded for 46% and not analysed, primary-care consultations not available) |
| 20 | Interpretation | Cautious overall interpretation considering evidence | Yes | M Discussion, paragraphs 1–3 and Limitations; M Conclusion |
| 21 | Generalisability | Discuss external validity | Yes | M Discussion, Limitations, final paragraph (adults from five birth years in an urban Scottish health system, limiting generalisability); M Discussion, paragraph 3 (illustrative transport scenarios, actual modes not recorded); M Methods, Temporal decomposition and illustrative population scenarios (scenario arithmetic, not estimates); S S9 (extrapolation to older populations not validated) |
| 22 | Funding | Source of funding and role of funders | Yes | M Abstract, Funding; M Methods, Role of the funding source (funders had no role in design, collection, analysis, interpretation, writing or the decision to submit); M Funding (sources and grants named; same statement on the funder role). Only the AI declaration (not a STROBE item) remains a [TBC] placeholder |
| RECORD 22.1 | Accessibility | How to access protocol, raw data or programming code | Partial | M Data sharing (access by application to NHS GGC Safe Haven); M Code availability (Zenodo, https://doi.org/10.5281/zenodo.23889450); no protocol statement |
